# Uncovering the Biology of Pre-symptomatic ALS: From Compensation to Collapse

**DOI:** 10.64898/2026.12.08.26369462

**Authors:** Christophe A. C. Freyre, Oleksandr Dergai, Joanne Wuu, Adrian Moliere, Michael Twarog, Wael Tadros, Zhaohui S. Qin, Volkan Granit, Nathan Carberry, Yindi Li, Anne-Laure Grignon, Anne Cooley, Alexandra Orr, Kyra Johnson, Sophie Lemire, Magdalena Koziczak, Robert Baloh, Lucie Bruijn, Michael Benatar

## Abstract

Phenoconversion to clinically manifest amyotrophic lateral sclerosis (ALS) is preceded by a stage of neuroaxonal degeneration. An understanding of other aspects of the biology of pre-symptomatic disease is, however, is just beginning to emerge. In this longitudinal SomaScan^®^ platform proteomic study, 517 cerebrospinal fluid (CSF) and 1,649 plasma samples from 38 phenoconverters, 70 patients with ALS, 137 pre-symptomatic pathogenic variant carriers and 163 controls were included. We identified 46 CSF and 103 plasma proteins whose levels changed prior to phenoconversion; characterized the longitudinal trajectory of these proteins; and annotated these proteins to inform the biology of pre-symptomatic disease. We also evaluated small panels of proteins for their utility in predicting phenoconversion. These results support the idea of a long compensatory stage of disease – characterized by synaptic and network remodeling, immune/inflammatory signaling, and proteostatic activity in the central nervous system, as well as a systemic shift in metabolic/endocrine, immune/inflammatory, proteostatic activity, and extracellular matrix remodeling. This stage of disease extends at least as far back as 10 years before phenoconversion. As these compensatory mechanisms fail, there is evidence of neuroaxonal loss, followed by secondary microglial activation centrally and skeletal muscle injury peripherally. Collectively, these results add to our understanding of the biology of pre-symptomatic ALS.

## INTRODUCTION

The longitudinal study of unaffected carriers of pathogenic genetic variants that markedly increase the risk of amyotrophic lateral sclerosis (ALS) and frontotemporal dementia (FTD) has been central to an increased understanding of the pre-symptomatic phase of disease. Studies such as *Pre-Symptomatic Familial ALS (Pre-fALS)* ^1^ have shown that blood and cerebrospinal fluid (CSF) levels of neurofilament proteins – both neurofilament light chain (NfL) ^2^ and phosphorylated neurofilament heavy (pNfH) ^3^ – increase prior to phenoconversion to clinically manifest disease. Since neurofilaments are core structural components of large myelinated axons ^4^ and their increasing abundance in CSF and blood reflects neuronal damage in either the central or peripheral nervous system ^5^, these findings provided evidence for a phase of axonal loss prior to the emergence of clinical manifestations of disease. More recent work has identified additional blood-based protein biomarkers, many of which are skeletal muscle in origin, that add value to NfL in predicting the risk and timing of phenoconversion ^6^.

While the rise in levels of neurofilaments and skeletal muscle proteins likely represent a decompensated stage of disease characterized by ongoing neuronal loss and skeletal muscle denervation, it has been proposed ^7, 8^, and indeed there is some pre-clinical evidence, that decompensation is preceded by a compensatory stage of disease ^9, 10^. Most of the *in vivo* human evidence relates to collateral sprouting in the peripheral nervous system ^11^, but supportive evidence for compensatory mechanisms in the central nervous system derives from imaging studies ^12^. The longitudinal study of pre-symptomatic ALS before and after phenoconversion provides a unique opportunity to better understand the compensatory stage of disease and to identify susceptibility/risk biomarkers that might be used to advance the goal of ALS prevention.

Here we describe the results of a large-scale proteomic analysis in both CSF and plasma collected from carriers of ALS and ALS/FTD pathogenic variants before and after phenoconversion. Through an evaluation of the temporal trajectories of dozens of CSF protein-based biomarkers, we provide *in vivo* biochemical evidence for a central compensatory stage of disease that is present about a decade before phenoconversion, followed by a loss of compensation a few years before phenoconversion that coincides with a rise in neurofilament levels. A parallel analysis of blood proteomic data reveals a prolonged compensatory stage of disease characterized by an immune-metabolic-proteostatic state shift, followed by the emergence of a skeletal muscle injury signature around the time of the rise in neurofilament. We then build upon these observations to develop predictive models that inform the future risk and timing of phenoconversion. Combined, these results shed new light on the temporal course of the biological underpinnings of disease and add to the emerging set of tools that will collectively enhance the design and implementation of clinical trials that aim to delay or prevent phenoconversion to clinically manifest disease.

## RESULTS

### Cohort description and participant characteristics

This proteomic study included participants from 4 parent studies: *Pre-fALS*, the Clinical Research in ALS (CRiALS) Biomarker study, and the CReATe Consortium Phenotype-Genotype-Biomarker (PGB1) and TRIALS READY (TR) studies. Details of *Pre-fALS* (NCT00317616) have previously been described ^1–3, 13, 14^. Briefly, *Pre-fALS* is a single-center study that recruits, from across North America, individuals who are carriers of any ALS (and ALS/FTD)-associated pathogenic variant and who, at the time of enrollment, are clinically pre-symptomatic. Pre-symptomatic carriers who develop clinically manifest disease during the course of follow-up are considered phenoconverters. CRiALS (NCT00136500) Biomarker is a companion study to *Pre-fALS*, serving to recruit both healthy controls and patients who already have clinically manifest ALS, to aid the interpretation of pre-symptomatic data from *Pre-fALS*. CRiALS Biomarker study procedures and clinical assessments mirror those used in *Pre-fALS*. Additional participants with clinically manifest ALS were drawn from CReATe PGB1 (NCT02327845), a multi-center natural history study of individuals with ALS and related disorders. Additional healthy controls were drawn from CReATe TRIAL READY (NCT03912987), also a multi-center natural history study. Participants in PGB1 and TR were evaluated serially to acquire longitudinal phenotypic data and biospecimens, and those included in this report were all from the University of Miami site. See Methods for additional details.

### Participant characteristics

1,649 plasma samples from 408 participants and 517 CSF samples from 217 participants were included. While the participants from whom CSF was available were a subset of the participants from whom plasma was available, we separately summarize for each matrix the number of people and samples included in the analysis (see Table 1 for demographic and clinical characteristics).

**Table 1.** Demographic and clinical characteristics.

| **Characteristic** |  | **Plasma Cohort** |  |  |  | **CSF Cohort** |  |  |  |
|  |  | **Healthy Control** | **Pre-symptomatic** | **Pheno-converter** | **Clinically Manifest ALS** | **Healthy Control** | **Pre-Symptomatic** | **Pheno-Converter** | **Clinically Manifest ALS** |
|---|---|---|---|---|---|---|---|---|---|
| **Number of participants** | N | 163 | 137 | 38 | 70 | 51 | 108 | 28 | 30 |
| **Sex, male** | N (%) | 68 (42%) | 51 (37%) | 16 (42%) | 34 (49%) | 23 (45%) | 36 (33%) | 12 (43%) | 20 (67%) |
| **Baseline age, years** | Mean (±SD) | 49 (±14) | 43 (±13) | 56 (±12) | 61 (±13) | 47 (±14) | 44 (±12) | 56 (±11) | 57 (±14) |
| **Genotype group** | N (%) |  |  |  |  |  |  |  |  |
| ***SOD1*** |  | -- | 64 (47%) | 29 (76%) | 13 (19%) | -- | 54 (50%) | 21 (75%) | 7 (23%) |
| ***C9orf72*** |  | -- | 64 (47%) | 6 (16%) | 8 (11%) | -- | 48 (44%) | 4 (14%) | 5 (17%) |
| **Other genes** |  | -- | 9 (6%)<sup>a</sup> | 3 (8%)<sup>b</sup> | 2 (3%)<sup>c</sup> | -- | 6 (6%)<sup>a</sup> | 3 (11%)<sup>b</sup> | 1 (3%)<sup>c</sup> |
| **Unknown** |  | -- | -- | -- | 47 (67%) | -- | -- | -- | 17 (57%) |
| **Years from onset to baseline (i.e. first sampling)** | Median (range) | -- | -- | -- | 1.66<br>(0 – 13.5) | -- | -- | -- | 1.86<br>(0.27-19.42) |
| **Number of participants with longitudinal visits** | N | 108 | 125 | 34 | 52 | 24 | 63 | 22 | 5 |
| **Total number of visits** | n | 510 | 720 | 224<sup>d</sup> | 195 | 101 | 271 | 107<sup>d</sup> | 38 |
| **Number of visits per person<sup>e</sup>** | Median (range) | 5<br>(2-9) | 5<br>(2-13) | 6<br>(2-17) | 3<br>(2-10) | 3<br>(2-5) | 3<br>(2-10) | 5<br>(2-8) | 3<br>(2-3) |
| **Follow-up duration, years<sup>e</sup>** | Median (range) | 1.31<sup>f</sup><br>(0.12-8.16) | 4.60<sup>g</sup><br>(0.46-13.62) | 3.88<sup>h</sup><br>(0.32-14.32) | 0.80<sup>f</sup><br>(0.16-3.14) | 2.23<sup>f</sup><br>(0.25.7.06) | 4.30<sup>g</sup><br>(0.57-13.07) | 4.43<sup>h</sup><br>(0.11-14.24) | 0.98<sup>f</sup><br>(0.54-1.31) |

-- : Not applicable
<sup>a</sup> Including 4 TARDBP, 3 CHCHD10, 1 FUS, and 1 VCP in plasma cohort; and 2 TARDBP, 1 CHCHD10, 1 FUS, and 1 VCP in CSF cohort.
<sup>b</sup> Including 1 TARDBP, 1 FUS, and 1 VCP
<sup>c</sup> Including 1 CHCHD10 and 1 OPTN in plasma cohort; and 1 CHCHD10 in CSF cohort.
<sup>d</sup> In plasma cohort, these included 179 pre- and 45 post-phenoconversion visits.  In CSF cohort, these included 80 pre- and 27 post-phenoconversion visits.
<sup>e</sup> Among those with longitudinal visits
<sup>f</sup> Time from baseline to last sampling
<sup>g</sup> Time from baseline to censoring (i.e. data cut-off)
<sup>h</sup> Time from baseline to phenoconversion

For the CSF analysis, the phenoconverter group comprised N=28 *Pre-fALS* participants who had phenoconverted to clinically manifest ALS, and for whom samples and accompanying phenotypic data were available before (N=23, n=80 visits) and after (N=14, n=27 visits) phenoconversion. To provide context and facilitate interpretation of data, we also included samples and data from N=51 controls (n=101 visits), N=108 pre-symptomatic pathogenic variant carriers who had not yet phenoconverted (n=271 visits), and N=30 patients with ALS (n=38 visits). N=24 (47%) controls contributed longitudinal CSF samples from multiple visits. For the plasma analysis, the phenoconverter group comprised N=38 *Pre-fALS* participants who had phenoconverted to clinically manifest ALS, and for whom samples and accompanying phenotypic data were available before (N=37, n=179 visits) and after (N=19, n=45 visits) phenoconversion. To provide context and facilitate interpretation of data, we also included samples and data from N=163 controls (n=510 visits), N=137 pre-symptomatic pathogenic variant carriers who had not yet phenoconverted (n=720 visits), and N=70 patients with ALS (n=195 visits). N=108 (66%) controls contributed longitudinal plasma samples from multiple visits. The high throughput SomaScan platform was used to quantify relative protein levels in plasma and CSF samples. A summary of the study design and statistical methods is shown in Extended Data Fig. 1.

### Temporal course of biomarkers across pre-symptomatic and clinically manifest ALS

The longitudinal trajectory of biomarkers prior to and following phenoconversion to clinically manifest ALS was examined using data from the phenoconverter and clinically manifest groups using a two-layer generalized additive mixed model (GAMM) analysis, with time indexed to years to/from phenoconversion. The longitudinal trajectory of biomarkers among participants who have remained pre-symptomatic was similarly evaluated. This analysis used a sample-size-matched 5-fold subset of pre-symptomatic non-converters indexed by years since first sample collection, so that converters and non-converters contributed comparable numbers of participants and visits to the trajectory comparison.

Of the 7,288 SOMAmers mapping to 6,401 proteins measured using the SomaScan platform, 46 CSF proteins (48 SOMAmers, including two for CHIT1) were significantly differentially regulated among phenoconverters while still pre-symptomatic compared to controls after correction for multiple testing using the Holm–Bonferroni method (adjusted p-value <0.05; Fig. 1a, Extended Data Fig. 2, Supplementary Table 1a). Using a more stringent nominal p-value threshold <0.01, 20 proteins [21 SOMAmers] remained significant. (Supplementary Table 1a). Significant changes in the levels of these proteins were not apparent among pre-symptomatic carriers who have not yet phenoconverted (Fig. 1b). Illustrative examples of protein trajectories among phenoconverters and those with clinically manifest ALS are shown in Fig. 1c. Consistent with prior observations, NEFL rose 3-4 years prior to phenoconversion and NEFH levels increased 1-2 years before conversion. The level of CHIT1, however, increased only in the year before phenoconversion. Of note, a large number of proteins were elevated at least as far back as 9-10 years before phenoconversion, with levels returning to those found among controls in the 1-2 years prior to conversion. The level of a single protein, GAPDH, is reduced as far back as 9-10 years prior to phenoconversion, returning to normal 1-2 years prior to phenoconversion. We next sought to determine whether the proteins showing pre-symptomatic changes converged on shared biological processes. To facilitate biological interpretation, we grouped the significant proteins into broad, non-mutually exclusive functional categories based on established gene ontology annotations and literature-supported roles (Supplementary Tables 1b and 1c). This framework revealed several recurrent biological themes: synaptic organization (e.g. CBLN4, ICAM5, LRFN2, LRRC4C, PCDH17, NETO1, NPTN, NRXN1), neuroaxonal dysfunction (e.g. CAPN2, SCN3B, SLIT1, YWHAH), proteostatic activity (e.g., ACP2, PDL3, PREP, UBL3), immune/ inflammatory signaling (e.g., CD200, GMFG, RAET1L), and a metabolic shift (GAPDH) (Fig. 1d-e).

**Figure 1.**
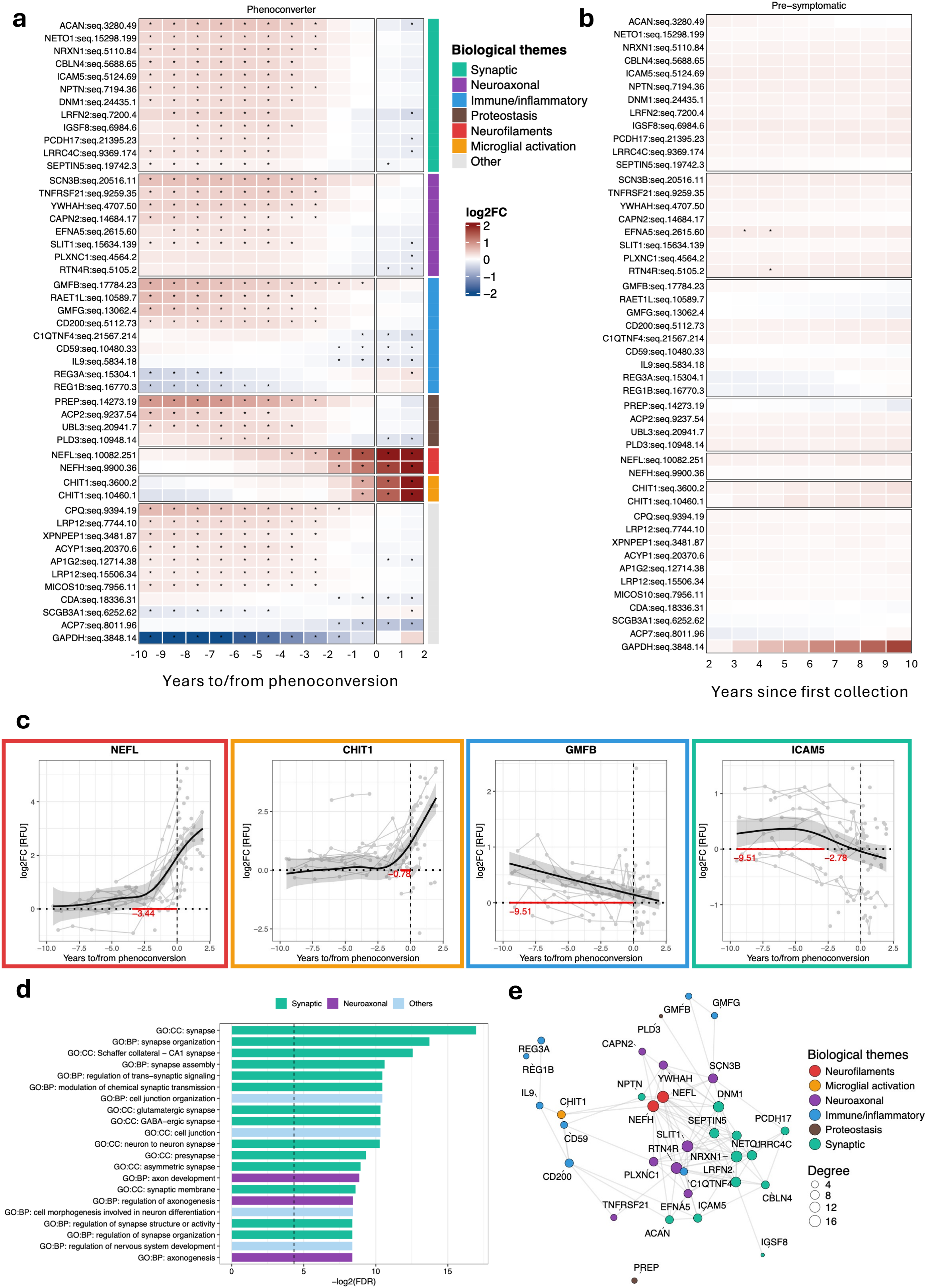
Longitudinal trajectory and biology of CSF protein biomarkers before and after phenoconversion. **(A)** Heatmap depicting 46 proteins (48 somamers) with significant changes in their relative abundance, compared to age- and sex-matched controls, during the pre-symptomatic and clinically manifest stages of disease among phenoconverters and those with clinically manifest ALS. The color scale reflects the direction and magnitude of log2fold change (log2FC), with warmer colors (red) indicating increased concentration and cooler colors (blue) decreased concentration relative to controls. Proteins are grouped by biological themes, as indicated by the color bar in the right-most column. The term ‘synaptic’ is used to refer to ‘synaptic organization’. Asterisks indicate Holm–Bonferroni adjusted p-values < 0.05. **(B)** Heatmap depicting the same 46 proteins in pre-symptomatic carriers who have not yet phenoconverted. This analysis used a sample-size-matched 5-fold subset of pre-symptomatic carriers indexed by years since first CSF sample collection, so that, in the analysis of protein concentrations, converters and non-converters contributed comparable numbers of participants and visits to the trajectory comparison. **(C)** Longitudinal trajectories of four proteins (NEFL, CHIT1 [seq.3600.2], GMFB and ICAM5), to further illustrate protein abundance (log2FC) relative to controls during the periods before and after phenoconversion. In addition to phenoconverters, participants with clinically manifest ALS are included with their reported date of symptom onset used as a proxy for timing of phenoconversion. The dots and connecting lines show the longitudinal data from individual participants. The black curve depicts the estimated mean longitudinal trajectory of protein abundance compared to age- and sex-matched controls in the first layer of generalized additive mixed model (GAMM); the shaded band denotes the 95% Bayesian credible interval (CrI) around the fitted mean trend. Horizonal red lines indicate the time periods during which relative protein abundance is significantly elevated (i.e., log2FC>0), with annotation of the timing of protein abundance change relative to phenoconversion. **(D)** Gene ontology analysis illustrating the most enriched biological themes during the pre-symptomatic stage of disease among phenoconverters. In this analysis, the term ‘neuroaxonal’ includes neurofilament proteins that are annotated separately in Fig. 1A. The dashed black line indicates the BH false discovery rate (FDR) α = 0.05 threshold with significant enriched pathways present on the right of the threshold. GO, gene ontology; CC, cellular component; BP, biological process. **(E)** Protein-protein interaction network analysis of GAMM-significant CSF biomarkers grouped by biological theme. Nodes, representing protein symbols, are colored by curated biological themes; edges represent interactions from the STRING v12.0 database.

In plasma of phenoconverters, 103 proteins (102 SOMAmers, including two for ART3) showed significant change in their differential abundance relative to controls (Holm adjusted p-value < 0.05; Fig. 2a, Extended Data Fig. 3, Supplementary Table 2a). (Seventy-four proteins [73 SOMAmers] remained significant at Holm adjusted p-value < 0.01, Supplementary Table 2a) Significant changes in the levels of these proteins were not apparent among pre-symptomatic carriers who have not yet phenoconverted (Fig. 2b). Illustrative examples of protein trajectories among phenoconverters and those with clinically manifest ALS are shown in Fig. 2c. Plasma levels of skeletal muscle proteins (e.g. ACTN2, CA3, KLHL41, MYL11, MYOM2, PDLIM3, TNNI2, TNNT2) increased in the 1-5 years before phenoconversion. The level of some other proteins, however, rose ∼10 years prior to conversion. These proteins reflect extracellular matrix biology (MMP7) and immune/inflammatory signaling (CD200R1, IL17A/IL17F and LTA4H), as well as metabolic/endocrine function (CA2, GHR, and OXT), among others. Biological themes are summarized in Fig. 2d-e and Supplementary Tables 2b and 2c. Furthermore, a nuanced examination of skeletal muscle proteins based on a published single cell human skeletal muscle aging atlas ^15^, highlighted that the level of Z-disc specific proteins (e.g. ACTN2, PDLIM3,) increased 3-4 years prior to phenoconversion, with the level of proteins enriched in Type I and Type II fibers appearing to rise simultaneously in the year preceding phenoconversion (Extended Data Fig.4).

**Figure 2.**
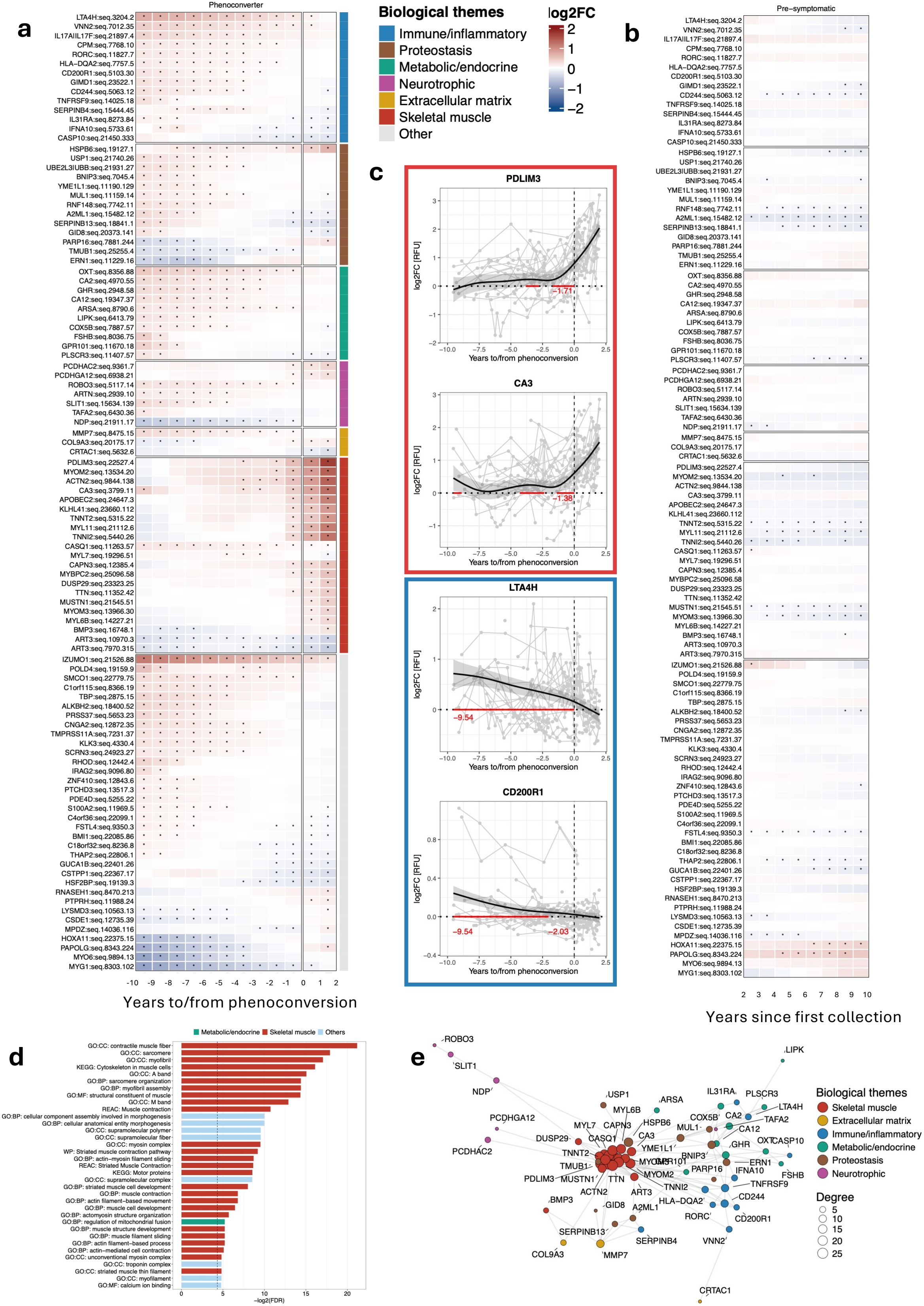
Longitudinal trajectory and biology of plasma protein biomarkers before and after phenoconversion. **(A)** Heatmap depicting 124 proteins (123 somamers) with significant changes in their relative abundance, compared to age- and sex-matched controls, during the pre-symptomatic and clinically manifest stages of disease among phenoconverters and those with clinically manifest ALS. The color scale reflects the direction and magnitude of log2fold change (log2FC), with warmer colors (red) indicating increased concentrations and cooler colors (blue) decreased concentration relative to controls. Proteins are grouped by biological themes, as indicated by the color bar in the right most column. Asterisks indicate Holm–Bonferroni adjusted p-values < 0.05. **(B)** Heatmap depicting the same 124 proteins among pre-symptomatic carriers who have not yet phenoconverted. This analysis used a sample-size-matched 5-fold subset of pre-symptomatic carriers indexed by years since first plasma sample collection, so that the analysis of protein concentrations among the non-phenoconverter and phenoconverter groups contributed comparable numbers of participants and visits to the trajectory comparison. **(C)** Longitudinal trajectories of four proteins (PDLIM3, CA3, LTA4H and CD200R1), to further illustrate relative protein abundance (log2FC) compared to controls during the periods before and after phenoconversion. In addition to phenoconverters, participants with clinically manifest ALS are included with their estimate date of symptom onset used as a proxy for timing of phenoconversion. The dots and connecting lines show the longitudinal data from individual participants. The black curve depicts the estimated mean longitudinal trajectory of protein abundance compared to age-and sex-matched controls in the first layer of generalized additive mixed model (GAMM); the shaded band denotes the 95% Bayesian credible interval (CrI) around the fitted mean trend. Horizonal red lines indicate the time periods during which relative protein abundance is significantly elevated (i.e., log2FC>0), with annotation of the timing of protein abundance change relative to phenoconversion. **(D)** Gene ontology analysis illustrating the most enriched biological themes during the pre-symptomatic stage of disease among phenoconverters. The dashed black line indicates BH false discovery rate (FDR) α = 0.05 threshold, with significant enriched pathways present on the right of the threshold. GO, gene ontology; CC, cellular component; BP, biological process; KEGG, Kyoto Encyclopedia of Genes and Genomes; REAC, Reactome Pathway Database; WP, WikiPathways. **(E)** Protein–protein interaction (PPI) network analysis of GAMM-significant plasma biomarkers grouped by biological theme. Nodes, representing protein symbols, are colored by curated biological themes; edges represent interactions from the STRING v12.0 database.

To summarize the temporal trajectory of biomarker changes, we constructed average GAMM plots for each biological theme in CSF and plasma (Fig. 3). In CSF, there is a modest differential regulation of proteins reflecting synaptic, proteostatic, innate immune, metabolic, and neuroaxonal function at least as far back as ∼9 years prior to phenoconversion, with normalization 2-3 years prior to phenoconversion. This is accompanied by a more marked elevation in neurofilament proteins, followed by an elevation in the microglial protein, CHIT1. In plasma, there is a modest differential regulation of proteins reflecting extracellular matrix, immune/inflammatory signaling, metabolic/endocrine function, proteostatic and neurotrophic biology in the ∼9 years prior to phenoconversion, with normalization 2-3 years prior to phenoconversion. This is accompanied by a more marked elevation of skeletal muscle proteins 1-2 years before phenoconversion.

**Figure 3.**
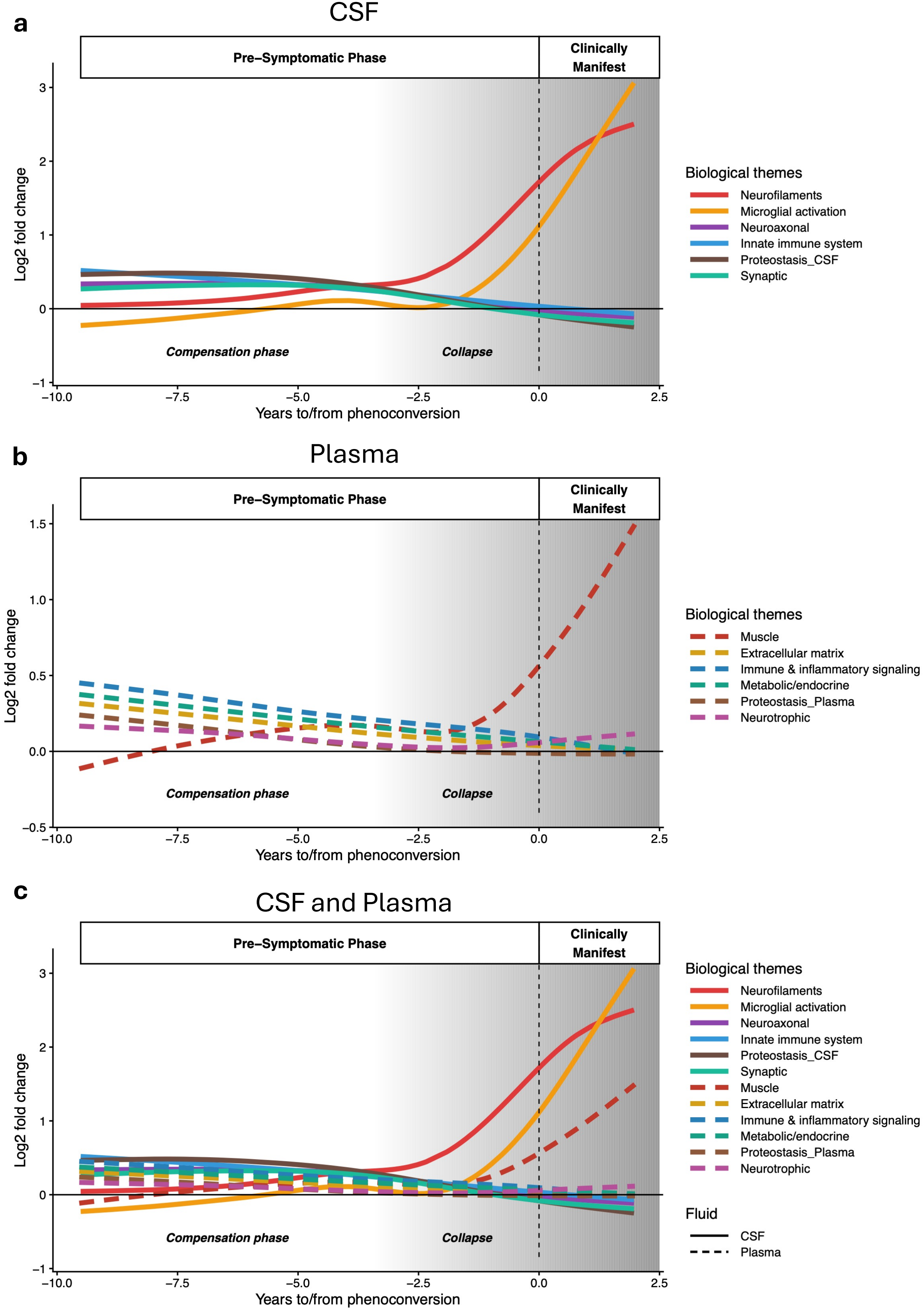
Compensation and collapse. **(A)** Average GAMM plots for each biological theme in CSF, where the x-axis shows years to/from phenoconversion while the y-axis shows log2FC relative to age- and sex-matched controls. There is a modest differential regulation of proteins reflecting synaptic, proteostatic, innate immune, and neuroaxonal function at least as far back as ∼9 years prior to phenoconversion, with normalization 2-3 years prior to phenoconversion. Normalization of this response is accompanied by a more marked elevation in neurofilament proteins, followed by an elevation in the microglial protein, CHIT1. Synaptic (teal) includes all 12 synaptic markers shown in Fig. 1A, neuroaxonal includes SCN3B, TNFRSF21, YWHAH, CAPN2, EFNA5, SLIT1; proteostasis includes PREP, ACP2, PLD3, UBL3; innate immune system includes GMFB, CD200, GMFG, RAET1L; neurofilaments include NEFL, NEFH; and microglial activation includes CHIT1. **(B)** Average GAMM plots of each biological theme in plasma with x- and y-axis similar to (A), but narrower range of log2FC on the y-axis. There is a modest differential regulation of proteins reflecting extracellular matrix, immune and inflammatory signaling, metabolic/endocrine function, proteostatic and neurotrophic biology in the ∼9 years prior to phenoconversion, with normalization 2-3 years prior to phenoconversion. Normalization of this response is accompanied by a more marked elevation of skeletal muscle proteins 1-2 years before phenoconversion. The following representative proteins were selected to represent individual biological theme: PDLIM3, MYOM2, ACTN2, KLHL41, TNNT2, TNNi2, MYL11, CA3 (muscle); MMP7 (extracellular matrix); ILA17A | IL17F , LT4H, CD200R1 (immune & inflammatory signaling); OXT, CA2, GHR (metabolic & endocrine); YME1L1, UBE2K3 | UBB, GID8, USP1, MUL1, BNIP3, RNF148, HSPB6, SERPINB13, A2ML1 (proteostasis); and PCDHGA12, SLIT1, ROBO3, ARTN, PCDHAC2, TAFA2 (neurotrophic). **(C)** Overlay of average GAMM plots from CSF (solid lines) and plasma (dashed lines) to more clearly illustrate the comparable degree of differential regulation of the adaptive/compensatory response and the lower magnitude of the skeletal muscle signature compared to that of neurofilaments and CHIT1. Vertical dashed line at time 0 indicates timing of phenoconversion to clinically manifest disease. Gradient of white-to-grey background shading indicates the transition from compensation to collapse in the ∼2-3 years prior to phenoconversion.

### Predicting phenoconversion

To explore which of the 46 CSF and 103 plasma proteins identified through the foregoing GAMM analysis were also associated with time-to-phenoconversion, we employed Cox proportional hazards models, with protein biomarker values (relative fluorescent units) as predictors. In CSF, both unadjusted and covariate (age, sex, genotype)-adjusted univariate models identified only NEFL and NEFH to be associated with time-to-phenoconversion, in analyses based on initial (or baseline) protein level (Supplementary Table 3a) as well as FDR-corrected time-dependent models utilizing longitudinal biomarker data (Extended Data Fig. 5a, Supplementary Table 3b). Time to phenoconversion was significantly shorter among those with higher (vs. lower) risk scores based on combined CSF NEFL and NEFH data (Extended Data Fig. 5b). In plasma, while covariate-adjusted models yielded no significant protein predictors (Supplementary Table 3c), unadjusted time-dependent Cox models identified 12 biomarkers associated with time-to-phenoconversion; all of these reflect skeletal muscle biology (Extended Data Fig. 5c, Supplementary Table 3d).

Since disease prevention trials would need to enrich for pathogenic carriers at high short-term risk of phenoconversion, we set about building models to predict whether a pre-symptomatic pathogenic variant carrier will phenoconvert to ALS within a certain timeframe. To narrow the search space from the ^∼^7,000 proteins quantified by SomaScan, we first performed a feature selection task to determine which proteins to include in subsequent predictive models. This analysis, performed separately for each matrix, yielded 136 CSF proteins (138 SOMAmers) and 330 plasma proteins (338 SOMAmers) significant across any of the prediction windows; 29 CSF and 56 plasma proteins were significant across all prediction windows (Supplementary Tables 4a and 4b). Model interpretability was assessed using SHapley Additive exPlanations (SHAP) ^16^ (Supplementary Figure 1). Logistic regression models that included either the 138 CSF proteins or the 338 plasma SOMAmers, along with clinical characteristics (age, sex, and genotype), were used to predict the event of phenoconversion across a range of time horizons (0.5, 1, 2, 3, 4 and 5 years). A greedy forward search was used to identify, for each time horizon, a protein signature that differentiated pre-symptomatic carriers who phenoconvert within the defined time horizon from those who do not. We also identified in each matrix a top set of 10 proteins that robustly contributed to the prediction of phenoconversion across all time horizons evaluated.

In CSF, ROC analyses of the time horizon-specific protein signature, top 10-protein panel, and NEFL alone all showed cross-validated AUCs in the 0.86 to 0.95 range across all time horizons, with overlapping 95% confidence intervals for all except the 2-year time horizon (where the time horizon-specific and the top 10-protein panels outperformed NEFL alone) (Figs. 4a and 4b, Supplementary Table 5a). The biology of the top CSF protein panel (Supplementary Table 5a) reflects axonal degeneration (NEFL, NEFH); extracellular matrix remodeling (MMP7, MMP12, TNC); innate immune activation and inflammatory signaling (TMEM106A, IFNAR1); and proteostatic activity (endosomal-lysosomal/ membrane trafficking, VPS9D1, TMEM106A, SMPDL3A). In plasma, because NEFL is not well detected by SomaScan due to matrix effects ^17^, we used PDLIM3, which had the best single-protein predictive performance, as benchmark. ROC analyses found that the time horizon-specific protein signature (AUC = 0.84-0.98), as well as the top 10-protein panel (AUC = 0.88-0.97), outperformed PDLIM3 alone (AUC = 0.17-0.79) across all prediction intervals (Figs. 4c and 4d, Supplementary Table 5b). The biology of the top 10 protein predictors (Supplementary Table 5b) reflects skeletal muscle (PDLIM3, NMRK2), immune signaling (ART3, CCL19), synaptic/neuronal function (VAMP1, DTNBP1, BLOC1S3), neurotrophic-repair signaling (EGFR, RAMP3) and possibly proteostatic activity (YY1).

Since the AUC is a global summary measure of predictive performance, we also determined, for each protein panel and across the 6 phenoconversion time horizons, the sensitivity and specificity at the threshold that maximized Youden’s index. In CSF, for NEFL alone, sensitivity ranged between 0.68-0.88, specificity ranged between 0.86-0.94. For the top 10 CSF protein signature, sensitivity and specificity across the timeframe horizons ranged between 0.66-1.00 and 0.90-0.95 respectively (Supplementary Table 5a). In plasma, with the exception of the 0.5 year time frame, sensitivity and specificity for PDLIM3 alone across timeframe horizons ranged between 0.55-0.82 and 0.50-0.77 respectively. For the top 10 plasma protein signature, sensitivity and specificity ranged between 0.86-0.94, and 0.73-0.85 respectively (Supplementary Table 5b).

Utilizing the results of the GAMM analysis, which yielded 48 CSF SOMAmers and 73 plasma SOMAmers exceeding a Holm-Bonferroni-adjusted p-value significance threshold, candidates were further restricted to those whose association with years to phenoconversion remained significant after iteratively excluding each phenoconverter one at a time. This left 9 unique CSF proteins (10 SOMAmers, as both aptamers for CHIT1 independently survived every leave-one-patient-out fold; ACYP1, CAPN2, CHIT1, NEFH, NEFL, PREP, SCN3B, SEPTIN5, SLIT1) and 25 unique plasma proteins (ACTN2, ALKBH2, APOBEC2, ARSA, BNIP3, C4orf36, CA3, CNGA2, COX5B, DUSP29, HSF2BP, IL31RA, KLHL41, LYSMD3, MUSTN1, MYL11, MYL6B, MYOM2, NDP, PCDHGA12, PDLIM3, THAP2, TNNI2, TNNT2, TTN). Elastic-net regression^18^ was then used to identify the subset of these ‘stable’ candidates that, together with age and sex, most accurately estimated years to phenoconversion in a leave-one-person-out truncated regression model. In CSF, a model that included CSF NEFL and NEFH alone estimated years to phenoconversion with an MAE of 1.86 with Pearson correlation (r) of 0.58. By contrast, a 3-protein panel (NEFL, NEFH and PREP) showed significant improvement, estimating years to phenoconversion with a mean absolute error (MAE) of 1.45 and a Pearson correlation (r) of 0.73 between estimated and actual years to phenoconversion, assessed out-of-sample (Fig. 4e and Fig. 4f, likelihood ratio test, P < 0.0001). In plasma, elastic-net regression did not select any of the 25 stable candidates as predictive of years to phenoconversion; a model restricted to the reference protein PDLIM3 performed no better than a model containing sex alone (MAE 2.12 versus 2.14; r = 0.09 versus −0.09), indicating that, under honest out-of-sample evaluation, no plasma protein provided predictive information about years to phenoconversion in this cohort. This result may, at least in part, reflect the absence of NEFL as an anchor for prediction models based on plasma proteins.

**Figure 4.**
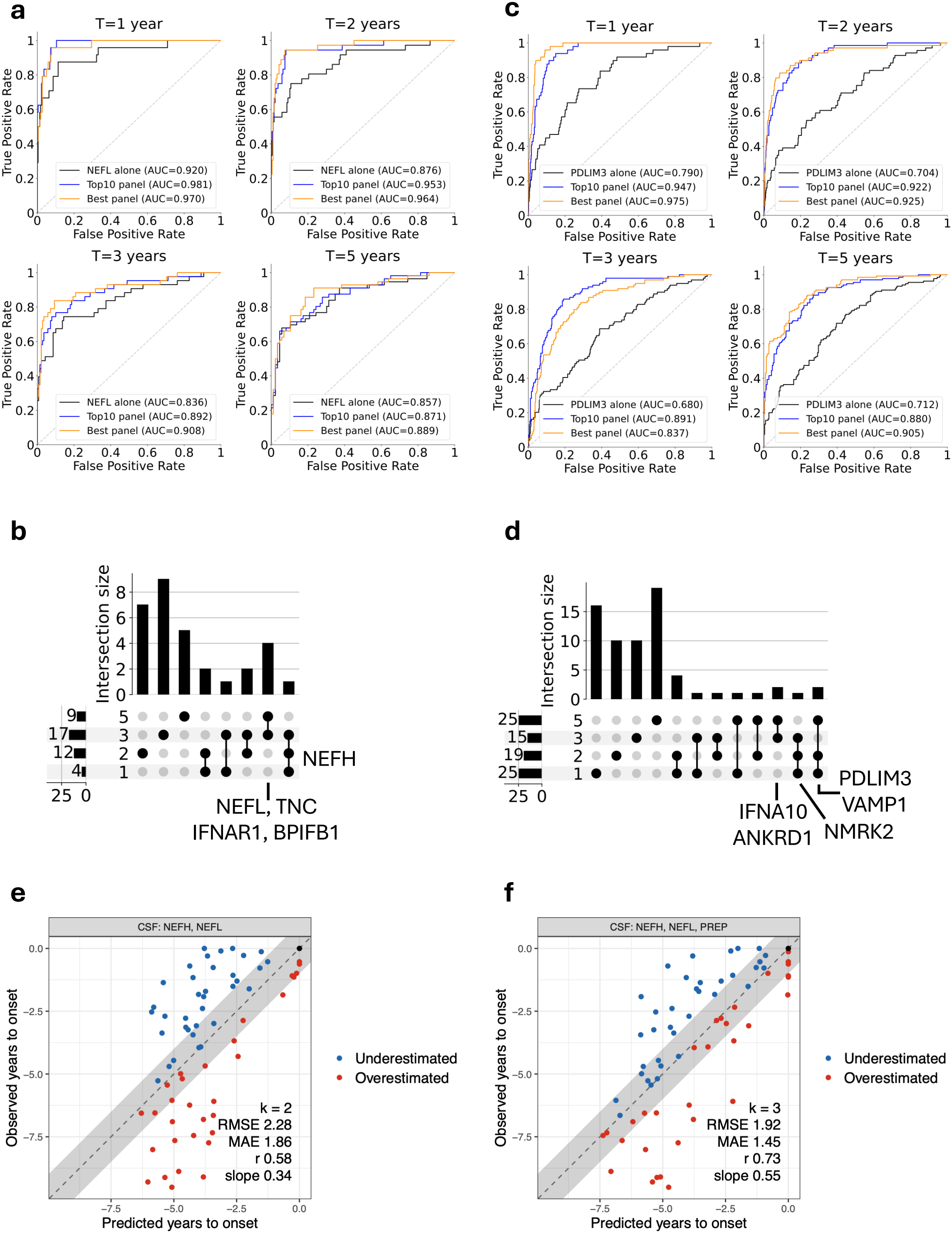
Phenoconversion event prediction and timing estimation. **(A)** ROC curves comparing the performance of three different models in CSF in predicting the event of phenoconversion across four time horizons (1, 2, 3 and 5 years). Black lines show results of NEFL alone. Gold lines how results of the optimal panel of proteins, with a unique combination of proteins contributing to this panel at different time points. Blue lines show results for a conserved panel of 10 proteins (top 10) across all time horizon predictions. **(B)** UpSet plot of protein sets identified by logistic regression to predict phenoconversion over the multiple timeframes. Horizontal bar chart (lower left) summarizes the number of proteins included in the optimal model for each time horizon, with NEFH contributing to phenoconversion event prediction across multiple timeframes. **(C)** ROC curves comparing the performance of three different models in plasma in predicting the event of phenoconversion across the same timeframes. Black lines show results of PDLIM3 alone. Gold lines how results of the optimal panel of proteins, with a unique combination of proteins contributing to this panel at different time points. Blue lines show results for a conserved panel of 10 proteins (top 10) across all time horizon predictions. **(D)** UpSet plot of protein sets identified by logistic regression to predict phenoconversion over the multiple timeframes. Horizontal bar chart (lower left) summarizes the number of proteins included in the optimal model for each timeframe, with PDLIM3 and NMRK2 each contributing to phenoconversion event prediction across multiple timeframes. **(E, F)** Scatterplots illustrating the relationship between observed and estimated (or predicted) time to phenoconversion for a 2-protein panel in CSF (NEFL, NEFH [E]) and 3-protein panel in CSF (NEFL, NEFH and PREP [F]). Red dots indicate overestimation and blue dots underestimation. The gray region represents an absolute difference of <1 year between observed and predicted values. r, Pearson’s correlation coefficient; MAE, mean absolute error (average absolute difference between predicted and observed); RMSE, root mean square error (average error between predicted and observed). Predicted values for preconverters (i.e. phenoconverters after phenoconversion) are capped at 0.

To assess whether the CSF panels behaves sensibly outside the population from which they were selected and evaluated, the phenoconverter-trained panel in CSF (NEFL, NEFH and PREP) was applied, without re-selection, to presymptomatic carriers who had not developed ALS at last follow-up. Because time to symptom onset is undefined for individuals who have not converted, this analysis used only control-adjusted protein residuals and sex as model inputs; follow-up duration was used solely to define the evaluation window (< 10 years) and was not supplied to either model as a predictor. IPredicted time to onset for 254 observations from 104 non-converters was concentrated well before the predicted-onset boundary (median −4.0 years, interquartile range −5.0 to −3.0), with only 0.4% of predictions falling at that boundary. The panel, therefore, generated predictions clustered near imminent onset in this population, as would be expected if the panel was mis-calibrated toward false-positive predictions of near-term phenoconversion; this observation is consistent with, but does not by itself establish, specificity of the panel, as no permutation-based null was evaluated for this comparison (Extended Data Figure 6).

### Biological aging

Previous studies have generated plasma proteomic-based biological clocks that estimate biological age using patterns of protein abundance ^19, 20^. We used these previously developed plasma-proteomic aging clock models (see Supplementary Table from Oh et al ^20^) to evaluate whether those with clinically manifest ALS showed signs of accelerated aging. Indeed, we found that the general models – conventional (utilizing all measured proteins) and organismal (only organ non-specific proteins)– as well as four organ-specific models (muscle, heart, liver and brain) showed accelerated age predictions in this group compared to controls (Extended Data Fig. 7a). We selected the brain, muscle and conventional models for further analysis. Among those with clinically manifest ALS, these trended towards an accelerated age in men compared to women, with the muscle and conventional models reaching significance (Extended Data Fig. 7b), in line with male ALS patients showing shorter survival than females^21^. In a combined analysis of phenoconverters and those with clinically manifest ALS, modeling the age gaps as smooth functions of time relative to phenoconversion revealed significant, nonlinear trajectories for the muscle (EDF = 6.1, FDR p < 0.001) and conventional (EDF = 5.3, FDR p < 0.001) clocks, characterized by a marked acceleration of biological aging around the time of phenoconversion, but not for the brain clock (Extended Data Fig. 7c). Importantly, the age gap did not increase prior to phenoconversion. Decomposition of the increase in predicted age into protein contributions showed that, for the conventional clock, the increase was distributed across many proteins, led by pleiotrophin and carbonic anhydrase III (PTN; 19% CA3 7% of the positive contributions, respectively), whereas the increase of the muscle clock was dominated by CA3 (84%; Extended Data Fig. 7d and Fig. 7e). In short, we found that clinically manifest ALS and aging are characterized by a shared plasma proteomic signature, which likely reflects a convergent damaged state, as accelerated age prediction does not precede phenoconversion.

### Replication

For a subset of CSF GAMM hits (NEFL, CHIT1, ICAM5), we were able to quantify protein concentrations using orthogonal immunoassays. The subset was selected based on representation of different biological themes (neuroaxonal degeneration, microglial activation, synaptic function) and the availability of suitable antibody pairs. For all proteins quantified, correlations between SomaScan levels and immunoassay concentrations were high: NEFL (Pearson r=0.95), CHIT1 (Pearson r=0.95) and ICAM5 (Pearson r=0.81) (Fig. 5a). Two-layer GAMM analysis revealed comparable temporal trajectories of protein biomarker changes whether based on SomaScan or immunoassay results (Fig. 5b and Fig. 5c), though with the NEFL signature emerging somewhat earlier based on immunoassay results.

**Figure 5.**
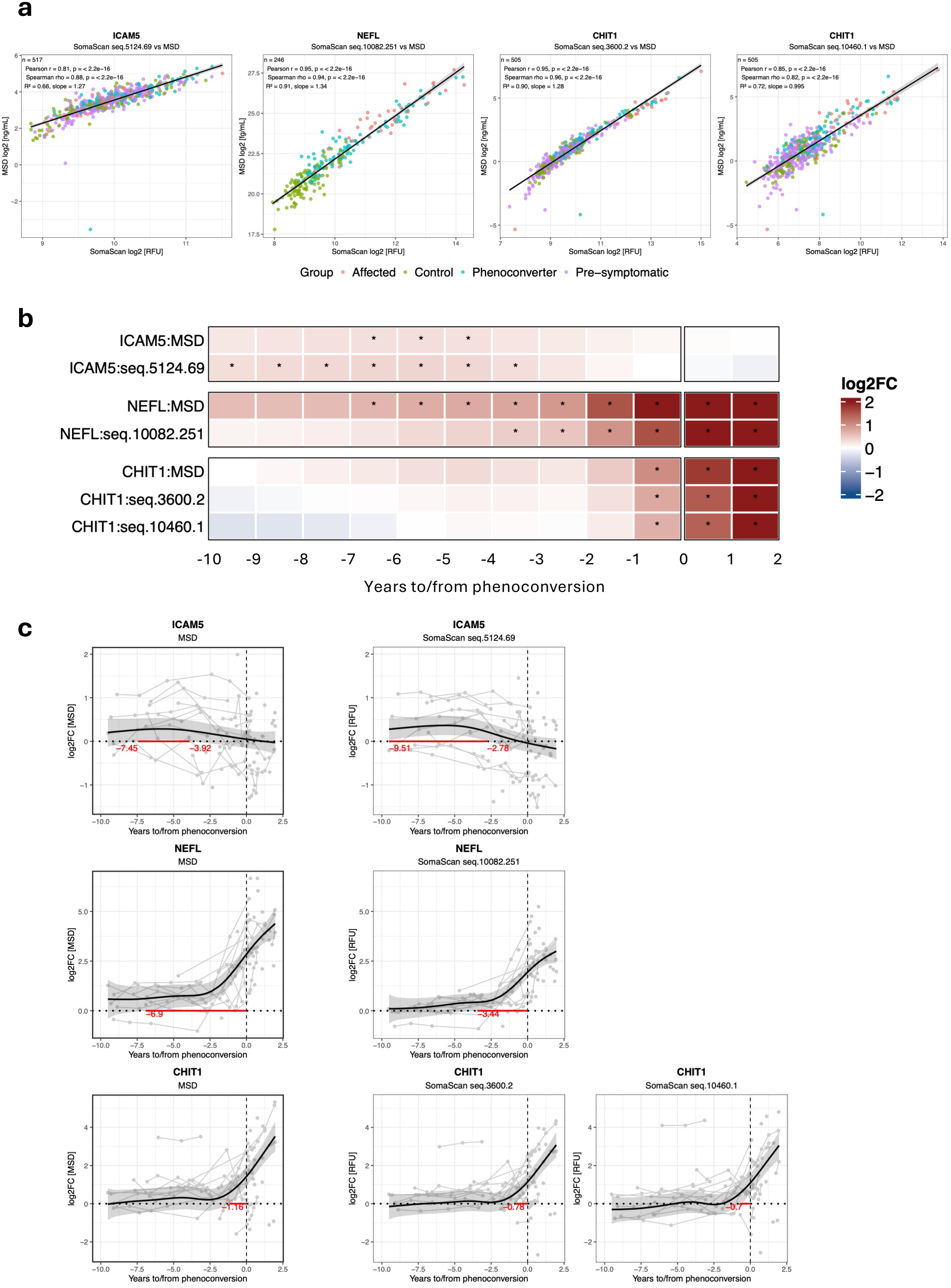
Immunoassay replication. **(A)** Scatterplots illustrating the correlation between individual proteins quantified via immunoassay vs. SomaScan. **(B)** Heatmap based on GAMM analysis using immunoassay data with significant changes in their relative abundance, compared to age- and sex-matched controls, during the pre-symptomatic and clinically manifest stages of disease among phenoconverters and those with clinically manifest ALS. The color scale reflects the direction and magnitude of log2fold change (log2FC), with warmer colors (red) indicating increased concentration and cooler colors (blue) decreased concentration relative to controls. **(C)** Longitudinal trajectories of three CSF proteins (ICAM5, NEFL, and CHIT1) based on immunoassay and SomaScan data to illustrate comparability of timing of relative protein abundance (log2FC) changes (relative to controls) during the periods before and after phenoconversion. In addition to pheno-converters, participants with clinically manifest ALS are included with their estimated date of symptom onset used as a proxy for timing of phenoconversion. The dots and connecting lines show the longitudinal data from individual participants. The black curve depicts the estimated mean longitudinal trajectory of protein abundance compared to age-and sex-matched controls in the first layer of generalized additive mixed model (GAMM); the shaded band denotes the 95% Bayesian credible interval (CrI) around the fitted mean trend. Horizonal red lines indicate the time periods during which relative protein abundance is significantly elevated (i.e., log2FC>0), with annotation of the timing of protein abundance change relative to phenoconversion.

## DISCUSSION

By integrating CSF and plasma proteomic data from a large number of healthy controls, pre-symptomatic pathogenic variant carriers, phenoconverters (with data available before and after conversion), and participants with clinically manifest ALS, this longitudinal study sheds new light on the biology of pre-symptomatic disease. It also expands the repertoire of potential susceptibility/risk biomarkers that might aid the prediction of phenoconversion and when it is likely to occur. Our findings have direct relevance to ALS prevention efforts.

In support of our prior Olink-based proteomic study in plasma ^6^, we now provide additional biochemical evidence to substantiate the idea that clinically manifest ALS is preceded by a long pre-symptomatic phase of disease that extends at least as far back as 10 years prior to phenoconversion. Here we added insights based on CSF proteomics to complement plasma proteomic data. In the central nervous system (i.e. in CSF) the prolonged pre-symptomatic stage of disease is characterized by a low-level signal that reflects synaptic organization, remodeling and plasticity (e.g. CBLN4, ICAM5, LRRC4C, NETO1, NPTN, NRXN1, SLIT1) as well as low-level proteostatic activity and immune/inflammatory signaling (Fig. 3A, Extended Data Fig. 8a). Systemically (i.e. in plasma) this prolonged pre-symptomatic stage of disease is characterized by immune/inflammatory signaling (e.g. IL17A/IL17F, LTA4H and CD200R1), metabolic/endocrine adaptation (e.g. OXT, CA2 and GHR), extracellular matrix remodeling (e.g. MMP7), and proteostatic activation (e.g. HSPB6) (Fig. 3B, Extended Data Fig. 8b). That both of these signatures are modest in magnitude and attenuate towards control levels as phenoconversion approaches, rather than increase monotonically when the neuro-axonal injury signature appears, suggest that these long-duration signals represent a period of adaptative homeostatic remodeling or plasticity (i.e. compensation). This compensatory phase, with different biology apparent in CSF and plasma, is followed by a loss of compensation in both central and peripheral compartments (reflected in the GAMM plots by a return to normal levels of these protein signals). In turn, this is followed by a marked rise in neurofilament proteins (NEFL, NEFH), indicative of neuro-axonal degeneration, beginning approximately three years before phenoconversion; and a lagged increase in CHIT1, likely reflecting secondary microglial activation, in the year prior to phenoconversion. Temporally following the rise in neurofilament proteins, and coinciding with the central microglial response, is a systemic (plasma) increase in skeletal muscle-associated proteins (e.g. TTN, MYOM2, MYOM3, ACTN2, TNNT2), consistent with the hypothesis that skeletal muscle injury results from denervation (Fig. 3C). While SomaScan does not provide reliable quantification of neurofilaments in plasma, likely due to a matrix effect ^17^, prior observations about the timing of the plasma NEFL increase ^2, 6^ are consistent with that observed in CSF in the current study. Importantly, the observed changes in plasma protein levels are not apparent among those who have not yet phenoconverted and do not reflect accelerated aging based on published biological clocks.

In addition to providing insights into the biology of pre-symptomatic ALS, we have also identified additional susceptibility/risk biomarker candidates that might aid phenoconversion prediction across a range of time horizons. In addition to NEFL, which is well established, we have demonstrated the value of CSF CHIT1 which, till now, had only been characterized as changing peri-phenoconversion without a clear understanding of whether changes preceded or followed clinically manifest disease ^22^. Other proteins of particular interest include CSF PREP and ICAM5 as well as plasma PDLIM3, ACTN2, LTA4H and CD200R1. PREP (prolyl oligopeptidase) has been implicated in protein aggregation and autophagy/ proteostasis ^23, 24^, with an early modest elevation and subsequent reduction in levels prior to phenoconversion perhaps reflecting an early compensatory proteostatic response. ICAM5 (intercellular adhesion molecular-5) is highly expressed in hippocampus and cerebral cortex, and specifically expressed by telencephalic neurons. Through its roles in dendritic maturation, synapse formation and activity-dependent plasticity, ICAM5 is more closely associated with synapto-dendritic turnover than with axonal degeneration ^25^. In addition, ICAM5 can be shed from the neuronal surface to generate soluble ICAM5, which has been implicated in neuro–immune communication through interactions with leukocyte integrins and modulation of microglial and inflammatory responses ^26^. These observations suggest that ICAM5 dynamics may predominantly capture synaptic remodeling, with potential secondary involvement in neuroimmune signaling. PDLIM3 (PDZ and LIM domain protein 3) and ACTN2 (alpha-actinin-2), both z-disc proteins, are among the skeletal muscle proteins whose levels change earliest with respect to timing of phenoconversion. Partial denervation alters muscle activation patterns, mechanical loading, calcium handling, and protein turnover before overt myofiber loss. Because the z-disc functions as a key mechanosensory and protein-quality-control hub within the sarcomere, z-disc proteins may be particularly sensitive to these early adaptive responses ^27–29^. LTA4H (leukotriene A4 hydrolase) and CD200R1 (CD200 receptor 1) are both regulators of the immune system response to injury, with CD200R1 playing an important role in restraining microglial activation ^30, 31^.

Importantly, the prediction analysis was conceptually distinct from the descriptive GAMM analyses. Although both approaches identified related biological signals, they addressed complementary questions and therefore prioritized different markers. GAMMs captured longitudinal protein changes preceding phenoconversion, including modest but consistent group-level effects. Many synaptic proteins identified in the CSF analysis, for example, showed statistically meaningful average shifts that were informative at the group level but modest in magnitude. In contrast, XGBoost prioritized features that best discriminated individuals who phenoconverted. Because correlated proteins can carry overlapping information, tree-based models may assign importance to one representative marker while assigning less importance to related markers. Thus, low SHAP importance should not be interpreted as evidence of biological irrelevance, and predictability should not be equated with mechanistic importance.

Major strengths of this study include the use of longitudinal proteomic data from both CSF and plasma as well as detailed information about the timing of phenoconversion, in the largest available series of phenoconverters with such data available. A notable limitation, however, and indeed of the SomaLogic technology more generally, is that neurofilament changes in plasma could not be detected and incorporated into our prediction models ^32^. Another important limitation of our study is the lack of an independent, but comparable, cohort for replication. More recently established pre-symptomatic cohorts are relatively nascent with limited person-years of follow-up and a small number of phenoconverters ^33, 34^. As these cohorts mature, it will be important to replicate the findings reported here. Notwithstanding this limitation at present, the results of this study are consistent with recently published plasma Olink proteomic data from a smaller subset of the *Pre-fALS* cohort ^6^. That analysis detected pre-symptomatic changes in proteins reflecting the biology of skeletal muscle, axonal injury and regeneration, extracellular matrix (ECM) and ECM interaction, as well as tumor necrosis factor mediated signaling. Moreover, in both studies, it was similarly possible to predict the event and timing of phenoconversion using a relatively small panel of proteins. The consistency of results across these two proteomic platforms, despite differences in the specific proteins detected, suggests that the results are robust.

The principal significance of this work derives from the light it sheds on the biology of pre-symptomatic ALS, providing *in vivo* evidence for a long compensatory phase of disease that reflects differing biology in the central nervous system (based on CSF) and peripherally (based on plasma). In the years preceding phenoconversion, this adaptive response wanes, followed by evidence of neuro-axonal degeneration, then microglial activation in CSF and skeletal muscle denervation in blood. Though the specific proteins associated with phenoconversion event prediction and timing estimation were different in CSF and blood analyses, the same underlying biology is consistently revealed. Despite our inability to capture plasma NEFL through the SomaScan platform, our finding that a small panel of CSF and plasma proteins are highly predictive of phenoconversion across a range of time horizons underscores the biological importance of these findings. Practical utilization of this panel, or of individual proteins contributing to this panel, as susceptibility/risk biomarkers, however, will benefit from additional immunoassay validation of leading candidates, as well as demonstration that the results of such immunoassays hold sufficient predictive value for use as eligibility criteria for trial enrollment or randomization. This work is currently ongoing. As data from a larger number of phenoconverters become available, it will also be important to interrogate the effects of genotype and to understand the extent to which the pre-symptomatic trajectory of protein biomarkers differs based on the underlying genetic cause of disease. In the meantime, the results reported here are immediately relevant to the design of future ALS prevention studies.

## Acknowledgements

The authors thank the study participants and their families for their altruism, commitment and contribution to advancing the understanding of pre-symptomatic ALS and efforts toward therapy development and disease prevention; past and current members of the Pre-fALS and CRiALS Biomarker study teams, as well as the CReATe PGB1 and TRIAL READY study teams at the University of Miami, for study coordination, data collection, and biospecimen collection; Peter M. Andersen at Umea University for genetic testing; Ludivine Flotte at Novartis for supporting the handling and registration of the samples; and Amir Muaremi at Novartis for helpful early discussions on computational and technical aspects of the project. Lastly, we thank the contracting teams at the University of Miami and Novartis, with special acknowledgment to Yao Cheng (Novartis), for their support in facilitating this collaborative work.

## Code availability

All codes used to perform the analyses and generate the figures will be available in a dedicated repository hosted on Zenodo at time of publication.

## Data availability

The publicly available human skeletal muscle single-nuclei and single-cell atlas data object was downloaded from https://www.muscleageingcellatlas.org. Requests for access to the SomaScan dataset and associated phenotypic data should be directed to the corresponding author. Provided that the planned research of the requesting institution is fully compliant with the Informed Consent and IRB approvals under which the original samples and phenotypic data have been collected, University of Miami may release said datasets via a Data Transfer Agreement.

## Supplementary material

Supplementary material is available online.

**Supplementary Data Figure 1. Feature selection to differentiate phenoconverters (while presymptomatic) from pre-symptomatic carriers (A)** Schematic representation of the feature section workflow. Pre-converters and pre-symptomatic longitudinal observations are selected within a specific window, i.e. the last 5, 4, 3, or 2 years before phenoconversion. The observations are separated into training and test sets. A classifier (eXtreme Gradient Boosting, XGBoost) is trained to identify the best features to discriminate between pre-converters and pre-symptomatics on a training set. The model performance receiver operating characteristic area under the curve (ROC-AUC) and features of importance are calculated on the test set. The process is repeated in a Monte Carlo cross validation scheme for 500 iterations. **(B)** The mean ROC-AUC curve averaged of the 500 runs of the Monte Carlo cross-validation scheme are reported for each time window for CSF (left) and plasma (right). **(C)** Venn diagrams representing the intersection of the hits across the time windows for CSF (left) and plasma (right). **(D)** UpSet plots showing the distribution of the intersection of the hits across the time windows for CSF (left) and plasma (right).

## METHODS

### Parent studies: cohort descriptions, ethics approvals, sample collection and processing

This proteomic study included participants from 4 parent studies: *Pre-fALS*, Clinical Research in ALS (CRiALS) Biomarker study, and CReATe Consortium Phenotype-Genotype-Biomarker (PGB1) and TRIAL READY (TR) studies. Details of *Pre-fALS* have previously been described ^1–3, 13, 14^. Briefly, *Pre-fALS* is a single-center study that recruits, from across North America, individuals who are carriers of any ALS-(or ALS/FTD)-associated pathogenic variant and who, at the time of enrollment, are clinically pre-symptomatic for ALS and FTD. Since its inception in 2007, *Pre-fALS* has been broadly inclusive regardless of participants’ geolocation and genotype, to maximize the representativeness of the study cohort and generalizability of the results. Participants undergo screening ^1^ as well as genetic testing and counseling ^13^ as needed. Eligible participants are enrolled in the *Pre-fALS* Cohort and followed longitudinally, with detailed phenotypic evaluations, biospecimen collections, and multi-modal biomarker procedures. If evidence of clinically manifest disease is found during baseline evaluation, the individual is excluded from the *Pre-fALS* Cohort and enrolled, instead, in the CRiALS Biomarker study (see below) and referred for clinical care. Notably, we do not regard these individuals as phenoconverters, a designation reserved for those who were pre-symptomatic at baseline and subsequently developed clinically manifest ALS or FTD. Among Cohort enrollees, the subset who choose not to learn their genetic test results (“non-disclosure” group) ^1^ comprise those who do and do not carry a pathogenic variant; the latter subgroup are effectively controls. CRiALS Biomarker is a companion study to *Pre-fALS*, serving to recruit both healthy controls and patients with clinically manifest ALS, to aid the interpretation of pre-symptomatic data from *Pre-fALS*. CRiALS Biomarker study procedures and clinical assessments mirror those used in *Pre-fALS*. Additional participants with clinically manifest ALS were drawn from CReATe PGB1, a multi-center natural history study of individuals with ALS and related disorders, in which participants were evaluated serially to acquire longitudinal phenotypic data and biospecimens. Additional healthy controls were drawn from CReATe TR, also a multi-center natural history study, in which participants were evaluated serially to acquire longitudinal phenotypic data and biospecimens.

PGB1 and TR participants included in this report were all from the University of Miami site. All 4 studies were approved by the University of Miami institutional review board (IRB), which also serves as the single IRB of record for the CReATe Consortium, and all study participants provided written informed consent.

Plasma and CSF samples were collected, processed, and stored according to strict standard operating procedures. Briefly, blood was collected in K2 EDTA tubes, centrifuged at 1,750 x g for 10 minutes at 4°C, and aliquoted for storage at −80°C. CSF was collected in polypropylene tubes, centrifuged (1,750g for 10 minutes at 4°C), aliquoted into polypropylene cryogenic sterile freestanding conical microtubes, frozen within ∼60 minutes of collection, and stored at −80°C.

### Proteomic studies and statistical analyses

The high-throughput SomaScan® platform was used to quantify relative levels of proteins in plasma and CSF samples. The SomaScan platform is based on modified single-stranded DNA aptamers (SOMAmer, Slow Off-rate Modified Aptamer) binding to specific protein targets with high specificity and sensitivity. The SomaScan Assay v4.1 used in this study measures 7,288 unique SOMAmers (of which 6,401 match human proteins), with a median intra-run and inter-run coefficients of variation (CV) of ∼5%.^35^ SomaScan analysis was performed at SomaLogic Inc. (Boulder, United States), with proteins quantified on Agilent hybridization arrays (Agilent Technologies) as previously described. ^36, 37^ Plasma samples were measured at 3 dilutions (20%, 0.5%, 0.005%) and CSF samples were measured at a single dilution (20%).

Plasma and CSF samples were randomized across plates by disease status, sex and genotype to achieve a balanced plate layout and avoid technical batch effects driven by plate; samples from the same person were included on the same plate.

Initial quality assessment and basic raw SomaScan® data processing was performed using a SomaLogic developed analysis pipeline. After extracting the array intensity, control probes were removed from the dataset. For CSF and plasma samples, raw intensities were normalized using adaptive normalization by maximum likelihood (ANML), quality control (QC), and outlier removal. (SomaLogic). Intensity values were log2-transformed. After standard data processing, 7288 SOMAmers matching 6401 proteins (by UniProt ID) corresponding to 6400 human genes analytes in plasma and CSF remained for analysis. All 7288 SOMAmers were retained for downstream statistical analysis. Samples with SOMAmer intensity distributions flagged as outlier were excluded from downstream analysis ^38^. Analyses were conducted separately for plasma and CSF, as protein quantification varied significantly between them.

### Temporal dynamics protein modeling with a two-layer generalized additive mixed model (GAMM)

To resolve protein-level trajectories around phenoconversion, log2-transformed SomaScan relative fluorescence unit (RFU) values were modelled with a two-layer generalized additive mixed model (GAMM), as previously described for plasma Olink data ^6^ and adapted here for SomaScan-based CSF and plasma proteomes. In the first layer, each SOMAmer was modelled in healthy controls only as a thin-plate smooth function of age (basis dimension k ≤ 10), with sex as a fixed effect and a participant-level random intercept. For every observation in the disease groups, relative abundance δ was then derived as the deviation from the predicted age- and sex-matched control values. In the second layer, δ was modelled as a smooth function of time, with a participant-level random intercept, separately for (i) phenoconverters (indexed by time to/from phenoconversion) and clinically manifest patients (indexed by years since reported onset of weakness) (YrSinceOs_ALS, range −10 to +2 yr; treatment-exposed visits excluded) and (ii) a sample-size-matched 5-fold subset of pre-symptomatic non-converters indexed by study follow-up duration (FUdur_yr, range 2–10 yr), so that the two groups contributed comparable numbers of participants and visits to the trajectory comparison. Significance of the smooth disease effect was assessed per SOMAmer and Benjamini–Hochberg-adjusted across the panel, with FDR thresholds of 0.05.

### GAMM heatmap and longitudinal plots visualization

For each SOMAmer, the GAMM-predicted log2 fold change versus controls was averaged within 1-year time bins, and within each bin we additionally computed the proportion of pointwise predictions whose 95% Bayesian credible interval crossed zero; bins for which this proportion fell below 0.5 were starred to flag locally robust deviations from the control trajectory. Bin-averaged matrices for the phenoconverter and matched pre-symptomatic-non-converter models were rendered side-by-side with ComplexHeatmap (R 4.4) using a symmetric divergent log2FC scale (−2/0/+2), with columns split into pre-symptomatic and peri-/post-conversion windows and rows split and clustered within an a priori biological-theme annotation. Due to substantial imbalance in the number of individuals in phenoconverter group (38 plasma, 28 CSF) and pre-symptomatics (137 plasma, 108 CSF) we implemented a boostrap-like approach in which presymptomatic individuals were randomly subsetted 5 times to match the number of phenoconverters for each matrix. Average log2FC and confidence interval for 1-year bins were reported on the heatmap.

### Biological theme annotation

To support pathway-level interpretation, every CSF and plasma protein significant at FDR < 0.05 in the GAMM was assigned to a single best-supported biological theme through a two-step procedure. First, a literature-grounded annotation (proposed theme, mechanistic rationale and any secondary thematic overlap) was generated for each protein by Claude Opus 4.7 (Anthropic). Second, every protein and its proposed annotation were manually verified against the primary literature protein-by-protein; the rationale was edited where needed. Subsequently, each protein was then assigned by Claude Opus 4.7 (Anthropic) to one best-supported theme. CSF proteins were grouped as neuroaxonal, synaptic, immune/inflammatory, proteostasis, neurotrophic or other, and plasma proteins as skeletal muscle, extracellular matrix, immune/inflammatory, proteostasis, neurotrophic, metabolic/endocrine or other.

### Pathway over-representation (ORA) analysis

For pathway enrichment analysis, we used an over-representation analysis (ORA) to test if the significant hits identified by the upstream GAMM analysis would significantly overlap with known functional gene sets. The analysis was run on the union of gene symbols mapping to the aptamers that reached statistical significance in the upstream GAMM analysis for the corresponding matrix. To reduce a potential bias from proteins assayed by SomaScan v4.1 panel, all unique gene symbols represented on the panel were used as the custom background for enrichment analysis. Human annotations from six databases were queried in a single call: Gene Ontology (GO) biological process, molecular function and cellular component, KEGG, Reactome and WikiPathways with adjusted p-value using Benjamini-Hochberg (BH) correction (FDR < 0.05). Only significant terms were retained. For display, the significant terms were ranked across all six sources by ascending adjusted p value and the top significant pathways were plotted as a horizontal bar chart with bar length proportional to -log₂(FDR). Each term was colored post-hoc with a biological theme by case-insensitive keyword matching of the term name against curated regular expressions (CSF: synaptic function, neuroaxonal; plasma: extracellular matrix, immune and inflammatory, metabolic and endocrine, neurotrophic, proteostasis, skeletal muscle), with first-match precedence and an “Others” bucket for unmatched terms, and bars were colored accordingly. The dashed vertical line at x = -log₂(0.05) ≈ 4.32 marks the Benjamini-Hochberg FDR = 0.05 significance threshold on the -log₂(FDR) axis.

### Time to phenoconversion

To assess the association between protein biomarkers and subsequent phenoconversion, we performed time-to-event analyses using Cox proportional hazards models that included longitudinal protein data from phenoconverters and pre-symptomatic individuals. For each SOMAmer, RFUs were corrected for plate effects using a python equivalent implementation of limma::removeBatchEffect. Values were subsequently z-scored using pooled all-visit means and standard deviations. Univariate Cox proportional-hazards models were fitted using baseline values for each of the 48 SOMAmers in the CSF GAMM shortlist, and the 102 SOMAmers in the plasma GAMM shortlist respectively. To leverage longitudinal proteomic measurements, we also fitted univariate time-dependent Cox models in which protein abundance was treated as a time-varying covariate updated at each visit. For each biomarker in each biofluid, two scenarios were evaluated: unadjusted (biomarker only) and adjusted for clinical covariates (baseline age, sex, and genotype group). Hazard ratios are reported per 1 SD of z-scored relative protein abundance with two-sided Wald P values. Multiple testing was controlled for using the BH procedure (FDR < 0.05) applied within each (biofluid × scenario × shortlist) combination. For the NEFL + NEFH composite signature, a baseline risk score was computed for each participant as a weighted sum of the two z-scored CSF SOMAmers, with weights estimated from a bivariate Cox model. The performance of the NEFL + NEFH signature was evaluated by comparing participants with high vs low risk score (median split) using Kaplan–Meier analysis and the log-rank test; 95% confidence intervals of the KM estimates were reported.

### Phenoconversion event prediction using participant-stratified Monte Carlo cross-validation (MCCV) and extreme gradient boosting (XGBoost)

This analysis included two groups: pre-symptomatic pathogenetic variant carriers and phenoconverters. For phenoconverters, only proteomic data from samples collected at or before phenoconversion (pre-converters) were included. Depending on the analysis configuration, samples were further restricted to those collected within a defined window prior to conversion e.g., up to 2, 3, 4, or 5 years before phenoconversion. To mitigate group imbalance, the pre-symptomatic carrier group was randomly down-sampled with a fixed random seed for reproducibility to match the number of phenoconverter observations. The two groups were then combined into a single binary classification dataset with phenoconverters labeled as (1) and pre-symptomatic carriers as (0).

For each defined window prior to phenoconversion, binary classification was performed using the extreme gradient boosting (XGBoost) algorithm (XGBClassifier, xgboost Python package). The model training was performed using Nvidia A30 GPU, using the device=“cuda” parameter and CuPy arrays. To obtain robust and unbiased performance estimates, a stratified Monte Carlo cross-validation (MCCV) scheme was employed with 500 independent iterations. In each iteration, participants, rather than individually sampled observations, were randomly allocated to training (80%) and test (20%) sets using stratified random sampling for each group, ensuring that all longitudinal samples from a given participant were confined to one of the two groups. This step ensured that longitudinal samples from the same participant were never split across training and test sets and prevented data leakage across train–test sets.

For each of the 500 splits, the trained model predicted the probability to belong to the pre-symptomatic or phenoconverter group on the held-out test set. The receiver operating characteristic (ROC) curves were computed, and the area under the ROC curve (AUC-ROC) was calculated using scikit-learn’s roc_auc_score. The overall model performance was summarized as the mean ± standard deviation of AUC across all 500 iterations.

Model interpretability was assessed using SHapley Additive exPlanations (SHAP). For each of the 500 train–test splits, SHAP values were computed on the test set using shap.TreeExplainer. Per-sample SHAP values were recorded alongside split indices and subsequently averaged across all splits in which each sample appeared in the test set. This yielded a single, robust estimate of each feature’s contribution to the model prediction for every observation. The mean absolute SHAP value across all samples was calculated for each feature to quantify overall feature importance. Features with a mean absolute SHAP value exceeding 0.01 were retained as potentially relevant predictors.

### Phenoconversion event prediction with greedy forward feature selection using logistic regression

For each biofluid, we built logistic-regression models to predict, from a single visit, whether a pre-symptomatic carrier will phenoconvert to ALS within a timeframe of *T* years, with *T* evaluated at T = 0.5, 1, 2, 3, 4 and 5 years. To preserve applicability in a clinical setting where longitudinal reference measurements or a matched control cohort may not be available, we modelled uncorrected RFUs rather than GAMM-derived log-fold-change values relative to controls, so that each prediction depended only on the proteomic measurement at that visit and on the subject’s own fixed covariates.

### Visit-level case–control labelling

Each longitudinal visit from the pre-symptomatic and phenoconverter groups was annotated as “case” or “control” relative to the horizon *T* evaluated at *T* = 0.5, 1, 2, 3, 4 and 5 years. For phenoconverters, we defined the time to conversion at each visit as the negative of the recorded years to phenoconversion; pre-conversion visits occurring within *T* years of onset were labelled cases, and pre-conversion visits occurring more than *T* years before onset were labelled controls. The first post-conversion visit per phenoconverter was additionally included as a case to capture the earliest post onset time point, while all other post-conversion visits and the visit recorded at the time of onset itself (*T* =0) were excluded. For pre-symptomatic subjects, we labelled a visit as a control only when the subject’s remaining follow-up after that visit was at least *T* years. In this way, we ensure a minimum conversion-free observation window. Pre-symptomatic visits with insufficient remaining follow-up were excluded, as we could not know whether the participant would or would not phenoconvert within the *T*-year interval.

### Covariate adjustment using limma-like residualisation

To remove assay-plate (batch), sex and genotype-group effects without introducing information leakage across cross-validation folds, a residualisation procedure inspired by the limma framework was applied independently within each cross-validation training fold. For a given training fold and for each candidate protein, we fitted an ordinary-least-squares (OLS) model regressing protein abundance on a design matrix comprising assay plate identifier, sex, and genotype group. The fitted coefficients were then applied to the full dataset (training and held-out test sets) to obtain predicted covariate effects, and the corrected abundance was defined as the residual plus the training-fold mean of the original protein values. This approach ensured that technical and demographic effects were removed without introducing information leakage across the cross-validation folds.

### Greedy forward feature selection with logistic regression

For each biofluid and each timeframe *T*, the identified SOMAmers from the Monte-Carlo cross-validated XGBoost + SHAP stability procedure described above (CSF, n = 138 SOMAmers, plasma n = 338 SOMAmers) were used as input for the logistic regression models. We performed a greedy forward-selection procedure that progressively added, one at a time, the candidate SOMAmer whose addition most improve the mean cross-validated area under the receiver-operating-characteristic curve (AUC-ROC) as appended to the selected set. Selection was initialized from the empty set and continued until no candidate SOMAmer improved the AUC or the signature reached 25 SOMAmers. Model performance at each step was estimated by five-fold grouped cross-validation (scikit-learn GroupKFold, grouped by unique subject identifier) such that multiple visits from the same subject were assigned to only one of the five folds, preventing within-subject information leakage. The number of folds was reduced automatically if either class contained fewer than five subjects. Within each fold the limma-style covariate correction described above was carried out first, after which an L2-regularised logistic-regression classifier was fitted on the training fold set and scored on the held-out test fold set. Per-fold AUC values were averaged to yield the step-level performance estimate. The best-performing model at each timeframe *T* was recorded, together with the ordered list of SOMAmers identified.

### Cross-timeframe conserved signature

To identify the most robust set of SOMAmers that contributed robustly across multiple prediction horizons, we aggregated the six per-timeframe selection (*T* = 0.5, 1, 2, 3, 4 and 5 years) ranked lists into a single protein-level ranking by Robust Rank Aggregation (RRA) ^39^. For each protein and each timeframe, we took the best (lowest) forward-selection rank across the SOMAmers mapped to that protein, normalized by the number of candidates in the pre-screened pool, and imputed the worst possible rank at timeframes where the protein was never selected. The RRA β-score was then computed as the Bonferroni-corrected minimum of the Beta(k, n − k + 1) cumulative-density values across order statistics, and the resulting p-values were adjusted across proteins by the Benjamini–Hochberg (BH) procedure to generate a RRA q-value. Proteins were ordered by ascending adjusted RRA q-value, with ties broken by the number of timeframes in which the protein was selected and then by the mean selection rank across those timeframes. For the CSF, three proteins (BPIFB1, IFNA8 and LECT2) remained tied on all three criteria for the tenth position of the signature (q = 1.00; selected in two timeframes; mean selection rank 6.5). This residual tie was resolved by alphabetical order of gene symbol, so BPIFB1 was retained as the tenth protein. This choice is arbitrary and carries no biological or statistical meaning. Since the six per-timeframe orderings are not fully independent, as subjects are shared across timeframes, we interpret the resulting q-values as descriptive summaries rather than strictly calibrated null probabilities. The top 10 proteins in each biofluid defined the corresponding conserved CSF (11 SOMAmers for 10 unique proteins) and plasma (10 SOMAmers for 10 proteins) robust signatures across timeframes.

### Model comparisons

For each timeframe *T* we compared 3 logistic-regression models fitted on the full labelled dataset after a single whole-dataset limma-style correction: (i) a single protein reference baseline using neurofilament light chain (NEFL) in CSF and PDZ-and-LIM-domain protein 3 (PDLIM3) in plasma; (ii) the top-10 conserved RRA signature derived above; and (iii) the best selected signature for that timeframe with a maximum of 25 SOMAmers. ROC curves and AUC values were reported, and intersections of the best timeframe signatures was performed using an Upset plot. For each model and each timeframe selected *T* we identified the threshold that maximized the Youden’s J statistic (sensitivity + specificity − 1), which represents the point that optimally balances sensitivity and specificity. The corresponding sensitivity, specificity, threshold and Youden’s J statistic values were reported.

### Phenoconversion timing estimation

To identify protein biomarkers predictive of time to ALS phenoconversion(YrSinceOs_ALS), we employed a two-stage feature selection and prediction framework. For CSF and plasma separately, each SOMAmer’s abundance was modeled as a function of age, sex and subject identity (generalized additive mixed model; R package mgcv) in unaffected controls, and the deviation of each presymptomatic carrier’s observed abundance from this control-expected trajectory was computed as the residual. Association between this residual and time to symptom onset was tested in a second generalized additive mixed model with a subject-level random effect. Proteins with a Holm-adjusted P < 0.05 (CSF) or P < 0.01 (plasma) were carried forward as candidates and retained only if the association remained significant after refitting with each evaluation participant excluded in turn, excluding candidates whose significance depended on a small number of individuals. Retained candidates were entered into an elastic-net regularized regression (mixing parameter 0.5; R package glmnet) of time to onset, with the regularization parameter selected by leave-one-participant-out cross-validation, yielding a sparse protein panel per matrix. Predictive performance was estimated for each panel by leave-one-participant-out Tobit regression (R package AER) of time to onset on the panel proteins and sex, with values right-censored at symptom onset; accuracy (mean absolute error, root-mean-square error, Pearson correlation and calibration slope) was benchmarked in every case against an intercept-and-sex-only null model fit and evaluated identically. Because panel selection and evaluation above used only participants with a known (or estimated) time of phenoconversion (phenoconverters and affected individuals), we additionally assessed panel behavior in presymptomatic carriers followed longitudinally who had not developed ALS at last follow-up. Control-adjusted residuals for the panel proteins were computed for these individuals using the same control-trained model as above; because time to symptom onset is undefined in the absence of a conversion event, follow-up duration from the baseline visit was used only to define the evaluation window (follow-up < 10 years, consistent with the non-converter trajectory analysis) and was not used as a model covariate. The converter-trained Tobit panel (fit once, without re-selection) was applied to these residuals to generate a predicted time to onset for each non-converter observation, right-censored as above. A panel with poor specificity would be expected to generate predictions clustered near the censoring boundary (imminent onset); predictions concentrated away from this boundary were taken as evidence against such miscalibration, while acknowledging that this comparison lacked a permutation-based null and did not itself establish specificity.

### Biomarker cascade visualization

Group-level trajectories were constructed from the generalized additive mixed-model (GAMM) predictions described above (Methods, “Temporal dynamics protein modeling with a two-layer generalized additive mixed model (GAMM)”). Markers were curated into six biological themes per fluid (CSF: synaptic, neuroaxonal, proteostasis, innate immune, neurofilaments, microglial activation; Plasma: muscle, extracellular matrix, immune and inflammatory signaling, metabolic/endocrine, proteostasis, neurotrophic). When multiple aptamers mapped to the same protein, each aptamer was retained as an independent member of its theme. The biological theme-level estimator is a mean of included aptamers. At each time point, the theme-level log₂ fold change was computed as the unweighted mean of the per-marker predictions across all aptamers assigned to the biological theme. The mean trajectory is drawn as a single-colored line per biological theme on a shared y-axis of log₂ fold change from baseline controls.

To visualize uncertainty for each biological theme, a 95% confidence ribbon was calculated by averaging the upper and lower confidence bounds of all aptamers within the theme and plotting this ribbon around the theme-level mean. This approach preserves the width of a representative single-marker confidence interval.

In all panels, the horizontal axis is anchored at the time of clinical disease onset (phenoconversion; vertical dashed line at year 0). A background shading scheme marks a putative “compensation” window from year −9.51 to year −3.44 (unshaded) and a “collapse” window from year −3.44 to year +2.5 (a white-to-grey left-to-right gradient), with pre-symptomatic and clinically manifest regions boxed above the plotting area.

To summarize the group-level signal in pre-symptomatic non-converter carriers, we used a second GAMM-based analysis. Briefly, pre-symptomatic carriers were randomly subsampled, without replacement, to match the number of phenoconverters, and the two-layer GAMM was refit to each matched subset. The subsampling-and-refitting procedure was repeated five times to reduce variance due to subject selection. From these fits, each pre-symptomatic subject contributed, for each marker, an estimate of the observed-minus-control-predicted log₂ fold change at each sampled visit. The per-visit deltas were first averaged across all five folds and then across visits to give a single subject-level score for each marker. For each biological theme, subject-level marker scores were then averaged across all markers assigned in that theme producing a single theme-level score per subject. The point-and-interval information at the left margin of each Extended Data Fig. 8 panel denotes the across-subject mean and two-sided 95% t-confidence interval of the subject-level theme scores. This pre-symptomatic information summary is positioned at the left margin of the plot purely as a visual anchor and does not reference a specific time point on the trajectory axis.

### Orthogonal immunoassay validation for ICAM5, CHIT1, and NEFL measurements in CSF

CSF ICAM5 and CHIT1 were measured using assays adapted to the MSD GOLD 96-well Small Spot Streptavidin SECTOR plate (Meso Scale Diagnostics, MSD), using labeled capture and detection antibodies (Abcam: ab302771, ab302772, ab259619, ab259620) and calibrators (Sino Biological: 16050-H08H, 11223-H08H). Every sample, calibrator and control was run in duplicate in adjacent wells. CSF was diluted 1:25. The plates were read on an MSD MESO SECTOR S 600. ICAM5 and CHIT1 concentrations were interpolated from calibrator data, which were fit with an asymmetric five-parameter logistic (5PL) regression in GraphPad Prism.

CSF NEFL was measured with the S-PLEX Neurofilament L kit (Meso Scale Diagnostics, MSD) following the manufacturer’s standard protocol. Samples were assayed across seven plates. Every sample, calibrator and control was run in duplicate in adjacent wells. CSF was diluted 1:40 in PBS/Diluent 64. Four samples that were out of range at 1:40 were re-assayed at 1:80. The plates were read on an MSD MESO QuickPlex SQ 120MM (Model 1300). NEFL concentrations were interpolated from calibrator data, which were fit with a four-parameter logistic (4PL) regression using 1/Y² weighting in GraphPad Prism.

Immunoassay measurements were matched to the SomaScan samples by participant and visit. Non-numeric, missing and non-positive values were excluded before log2 transformation. Each analyte was modelled with the same two-layer GAMM used for SomaScan: a control baseline adjusted for age and sex, followed by a smooth function of time to/from phenoconversion in phenoconverters and clinically manifest patients (−10 to +2 yr). Trajectories and 1-year-bin heatmaps were displayed next to the GAMM fits of the matching SOMAmers (CHIT1: seq.3600.2, seq.10460.1; ICAM5: seq.5124.69; NEFL: seq.10082.251), using the same significance criteria as in Fig. 1. Agreement between platforms was assessed by comparing log2 SomaScan RFU with log2 immunoassay concentration in all CSF samples measured by both methods, using Pearson and Spearman correlation with an ordinary least-squares fit.

### Biological aging in clinically manifest and pre-symptomatic ALS/FTD

Organ aging models were applied using the organage Python package (version 1.0.0) (https://github.com/hamiltonoh/organage). The models are described in detail in the original publication ^20^. The models were applied to ANML-normalized SomaScan v4.1 expression data in RFU units. Only the 13 non-cognition models were used (11 organ-specific models, the organismal and the conventional model). Since age gaps were correlated with chronological age, we followed the recommendation of the package authors to compute age gaps relative to the control samples of our study. For each clock, we fitted a LOWESS curve (span 2/3, five robustifying iterations; statsmodels) to the relationship between chronological age and predicted biological age using only control samples. This control-derived curve was then used to estimate the expected predicted age for all samples at their respective chronological ages. Age gaps were calculated as the deviation of the predicted age from this control-based expectation. Finally, age gaps were z-scored using the mean and standard deviation of the control group’s age gaps to enable standardized comparisons across clocks. After this normalization, age gaps of controls were no longer correlated with chronological age (|r| <= 0.1 for all clocks).

### Group and sex comparisons

Organ-specific linear mixed-effects (LME) models were fitted separately per clock using the lme4 package in R ^40^, with restricted maximum likelihood (REML) estimation and a participant-level random intercept to account for repeated measurements. To compare clinically manifest patients with controls, disease group was modelled with chronological age and sex as fixed effects, and p-values were Benjamini-Hochberg-corrected across the 13 clocks. To test for an effect of sex, models for the brain, muscle and conventional clocks were fitted in clinically manifest patients only, with sex as the fixed effect of interest and chronological age and years since reported onset of weakness as covariates; p-values were Benjamini-Hochberg-corrected across the three clocks. To compare sexes over a comparable disease duration, observations from men with a time since onset exceeding the maximum observed in women (8.6 years) were excluded.

### Age-gap trajectories around phenoconversion

To characterize the nonlinear trajectory of the age gap around phenoconversion, GAMMs were fitted separately for the brain, muscle and conventional clocks using the mgcv package ^41^. Analyses included phenoconverters and clinically manifest patients, restricted to visits up to two years after conversion or onset (303 samples from 78 participants). Time was modelled as a thin-plate smooth (basis dimension k = 10), with chronological age and sex as parametric fixed effects and a participant-level random intercept specified as a random-effect smooth; models were fitted by REML. Group-level trajectories were predicted excluding the random intercepts, at the clock-specific mean age and averaged across sexes, with 95% confidence intervals. Nonlinearity was summarized by the effective degrees of freedom (EDF) of the smooth, and smooth-term p-values were Benjamini-Hochberg-corrected across the three clocks.

### Protein contributions to the age-gap increase

To identify the proteins driving the increase in age gap around phenoconversion, the change in predicted age of the muscle and conventional clocks was decomposed into per-protein contributions. The rate of change of predicted age equals the sum of per-protein contributions, each the product of the clock coefficient and the rate of change of the z-scored protein level (protein slope). Protein slopes were estimated in phenoconverters and clinically manifest patients with visits from one year before to two years after conversion or onset by fitting one LME model per protein with time, sex and the participant’s mean age as fixed effects and a participant-level random intercept (REML). Contributions were expressed as a percentage of the sum of all positive contributions for all proteins present in the two models. The slope of the normalized age gap over the same interval was estimated with the same LME structure.

### Cross-reference of the muscle plasma candidate proteins to a human skeletal muscle reference

The plasma muscle-associated proteins that emerged from GAMM analysis was cross-referenced to a publicly available human skeletal muscle single-cell / single-nucleus atlas ^15^ to resolve the potential cellular origin of the plasma signal. The atlas reported UMAP embeddings as well as the author-provided cell-type annotations were used as reported without re-clustering or re-annotation. The 21 skeletal muscle protein hits from the GAMM analysis were converted to their gene counterparts and their gene expression pattern in the atlas was summarized as a dot plot in which each row is one gene, each column is one cell type, the dot size encodes the fraction of cells of that type expressing the gene, and the dot color encodes expression standardized per gene across all cell types (relative abundance). Genes were then partitioned on the basis of the Fig. 8B distribution into four groups: slow-twitch (MF-I), fast-twitch (MF-II), Z-disc specific proteins, and pan-muscle. Key examples were selected, and their gene expression map was overlayed on the UMAP embedding and visually represented.

---

**Extended Data Table 1.** Hits from GAMM analysis in CSF (adjusted p-value < 0.01)

| Protein (denoted by gene name) | SOMAmer ID<sup>a</sup> | pvalue | adj.P.Val | Matrix |
|---|---|---|---|---|
| NEFL | seq.10082.251 | 0 | 0 | CSF |
| CHIT1 | seq.10460.1 | 0 | 0 | CSF |
| RAET1L | seq.10589.7 | 0 | 0 | CSF |
| CAPN2 | seq.14684.17 | 0 | 0 | CSF |
| SCN3B | seq.20516.11 | 0 | 0 | CSF |
| CHIT1 | seq.3600.2 | 0 | 0 | CSF |
| NEFH | seq.9900.36 | 0 | 0 | CSF |
| GMFB | seq.17784.23 | 4.58E-07 | 0.00334 | CSF |
| ACP7 | seq.8011.96 | 5.08E-07 | 0.00370 | CSF |
| SEPTIN5 | seq.19742.3 | 5.23E-07 | 0.00380 | CSF |
| ACYP1 | seq.20370.6 | 5.93E-07 | 0.00432 | CSF |
| LRRC4C | seq.9369.174 | 6.40E-07 | 0.00466 | CSF |
| CDA | seq.18336.31 | 7.37E-07 | 0.00536 | CSF |
| SLIT1 | seq.15634.139 | 7.41E-07 | 0.00539 | CSF |
| PREP | seq.14273.19 | 7.49E-07 | 0.00545 | CSF |
| GAPDH | seq.3848.14 | 7.80E-07 | 0.00567 | CSF |
| ACP2 | seq.9237.54 | 1.04E-06 | 0.00756 | CSF |
| CD59 | seq.10480.33 | 1.09E-06 | 0.00795 | CSF |
| NETO1 | seq.15298.199 | 1.31E-06 | 0.00952 | CSF |
| AP1G2 | seq.12714.38 | 1.33E-06 | 0.00966 | CSF |
| PLD3 | seq.10948.14 | 1.34E-06 | 0.00972 | CSF |

<sup>a</sup>2 SOMAmers for CHIT1

**Extended Data Table 2.**
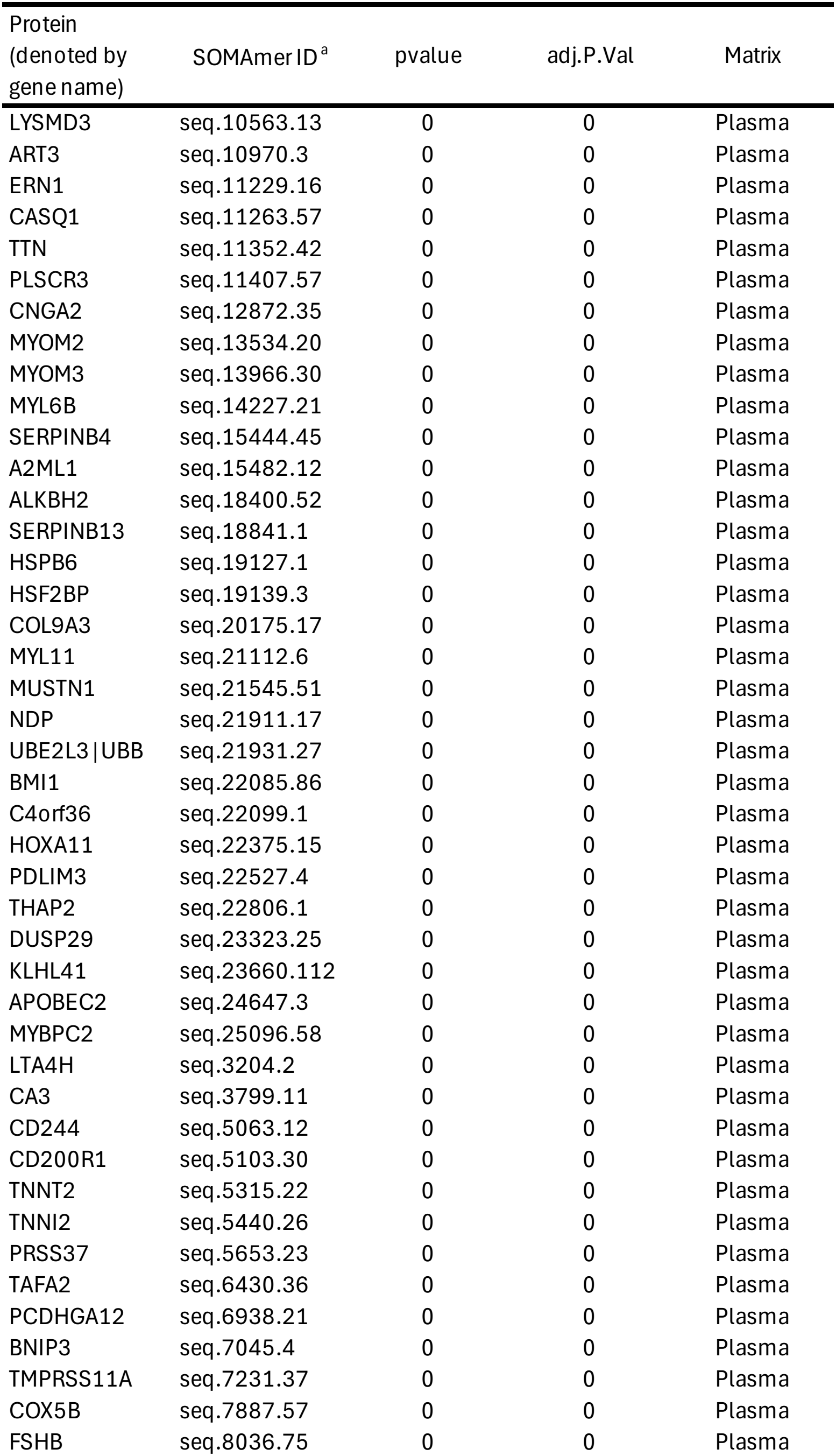
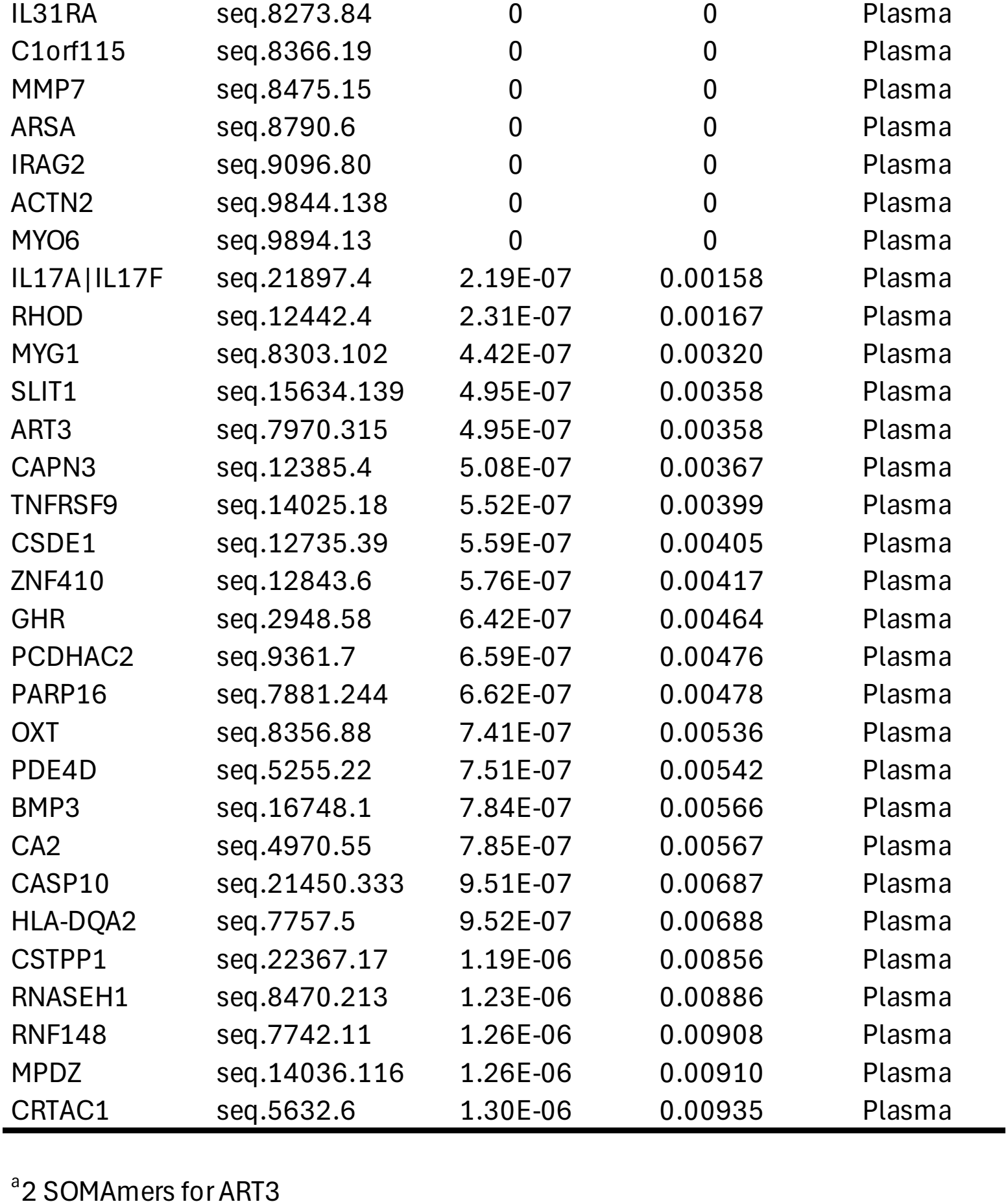
Hits from GAMM analysis in plasma (adjusted p-value < 0.01)

| Protein (denoted by gene name) | SOMAmer ID<sup>a</sup> | pvalue | adj.P.Val | Matrix |
|---|---|---|---|---|
| LYSMD3 | seq.10563.13 | 0 | 0 | Plasma |
| ART3 | seq.10970.3 | 0 | 0 | Plasma |
| ERN1 | seq.11229.16 | 0 | 0 | Plasma |
| CASQ1 | seq.11263.57 | 0 | 0 | Plasma |
| TTN | seq.11352.42 | 0 | 0 | Plasma |
| PLSCR3 | seq.11407.57 | 0 | 0 | Plasma |
| CNGA2 | seq.12872.35 | 0 | 0 | Plasma |
| MYOM2 | seq.13534.20 | 0 | 0 | Plasma |
| MYOM3 | seq.13966.30 | 0 | 0 | Plasma |
| MYL6B | seq.14227.21 | 0 | 0 | Plasma |
| SERPINB4 | seq.15444.45 | 0 | 0 | Plasma |
| A2ML1 | seq.15482.12 | 0 | 0 | Plasma |
| ALKBH2 | seq.18400.52 | 0 | 0 | Plasma |
| SERPINB13 | seq.18841.1 | 0 | 0 | Plasma |
| HSPB6 | seq.19127.1 | 0 | 0 | Plasma |
| HSF2BP | seq.19139.3 | 0 | 0 | Plasma |
| COL9A3 | seq.20175.17 | 0 | 0 | Plasma |
| MYL11 | seq.21112.6 | 0 | 0 | Plasma |
| MUSTN1 | seq.21545.51 | 0 | 0 | Plasma |
| NDP | seq.21911.17 | 0 | 0 | Plasma |
| UBE2L3\|UBB | seq.21931.27 | 0 | 0 | Plasma |
| BMI1 | seq.22085.86 | 0 | 0 | Plasma |
| C4orf36 | seq.22099.1 | 0 | 0 | Plasma |
| HOXA11 | seq.22375.15 | 0 | 0 | Plasma |
| PDLIM3 | seq.22527.4 | 0 | 0 | Plasma |
| THAP2 | seq.22806.1 | 0 | 0 | Plasma |
| DUSP29 | seq.23323.25 | 0 | 0 | Plasma |
| KLHL41 | seq.23660.112 | 0 | 0 | Plasma |
| APOBEC2 | seq.24647.3 | 0 | 0 | Plasma |
| MYBPC2 | seq.25096.58 | 0 | 0 | Plasma |
| LTA4H | seq.3204.2 | 0 | 0 | Plasma |
| CA3 | seq.3799.11 | 0 | 0 | Plasma |
| CD244 | seq.5063.12 | 0 | 0 | Plasma |
| CD200R1 | seq.5103.30 | 0 | 0 | Plasma |
| TNNT2 | seq.5315.22 | 0 | 0 | Plasma |
| TNNI2 | seq.5440.26 | 0 | 0 | Plasma |
| PRSS37 | seq.5653.23 | 0 | 0 | Plasma |
| TAFA2 | seq.6430.36 | 0 | 0 | Plasma |
| PCDHGA12 | seq.6938.21 | 0 | 0 | Plasma |
| BNIP3 | seq.7045.4 | 0 | 0 | Plasma |
| TMPRSS11A | seq.7231.37 | 0 | 0 | Plasma |
| COX5B | seq.7887.57 | 0 | 0 | Plasma |
| FSHB | seq.8036.75 | 0 | 0 | Plasma |
| IL31RA | seq.8273.84 | 0 | 0 | Plasma |
| C1orf115 | seq.8366.19 | 0 | 0 | Plasma |
| MMP7 | seq.8475.15 | 0 | 0 | Plasma |
| ARSA | seq.8790.6 | 0 | 0 | Plasma |
| IRAG2 | seq.9096.80 | 0 | 0 | Plasma |
| ACTN2 | seq.9844.138 | 0 | 0 | Plasma |
| MYO6 | seq.9894.13 | 0 | 0 | Plasma |
| IL17A\|IL17F | seq.21897.4 | 2.19E-07 | 0.00158 | Plasma |
| RHOD | seq.12442.4 | 2.31E-07 | 0.00167 | Plasma |
| MYG1 | seq.8303.102 | 4.42E-07 | 0.00320 | Plasma |
| SLIT1 | seq.15634.139 | 4.95E-07 | 0.00358 | Plasma |
| ART3 | seq.7970.315 | 4.95E-07 | 0.00358 | Plasma |
| CAPN3 | seq.12385.4 | 5.08E-07 | 0.00367 | Plasma |
| TNFRSF9 | seq.14025.18 | 5.52E-07 | 0.00399 | Plasma |
| CSDE1 | seq.12735.39 | 5.59E-07 | 0.00405 | Plasma |
| ZNF410 | seq.12843.6 | 5.76E-07 | 0.00417 | Plasma |
| GHR | seq.2948.58 | 6.42E-07 | 0.00464 | Plasma |
| PCDHAC2 | seq.9361.7 | 6.59E-07 | 0.00476 | Plasma |
| PARP16 | seq.7881.244 | 6.62E-07 | 0.00478 | Plasma |
| OXT | seq.8356.88 | 7.41E-07 | 0.00536 | Plasma |
| PDE4D | seq.5255.22 | 7.51E-07 | 0.00542 | Plasma |
| BMP3 | seq.16748.1 | 7.84E-07 | 0.00566 | Plasma |
| CA2 | seq.4970.55 | 7.85E-07 | 0.00567 | Plasma |
| CASP10 | seq.21450.333 | 9.51E-07 | 0.00687 | Plasma |
| HLA-DQA2 | seq.7757.5 | 9.52E-07 | 0.00688 | Plasma |
| CSTPP1 | seq.22367.17 | 1.19E-06 | 0.00856 | Plasma |
| RNASEH1 | seq.8470.213 | 1.23E-06 | 0.00886 | Plasma |
| RNF148 | seq.7742.11 | 1.26E-06 | 0.00908 | Plasma |
| MPDZ | seq.14036.116 | 1.26E-06 | 0.00910 | Plasma |
| CRTAC1 | seq.5632.6 | 1.30E-06 | 0.00935 | Plasma |

<sup>a</sup>2 SOMAmers for ART3

**Extended Data Figure 1.**
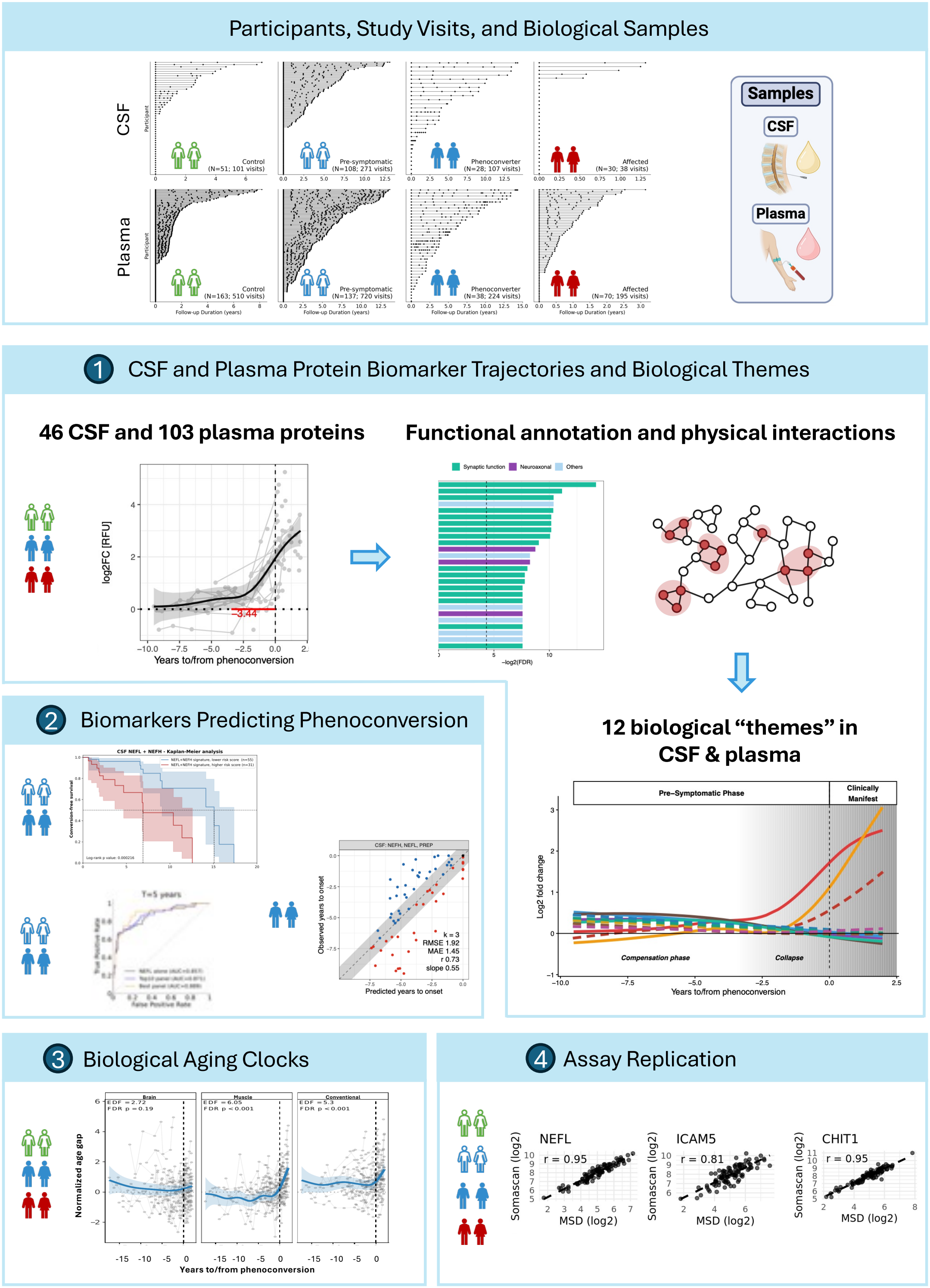
Study schema. Using longitudinal CSF and plasma data from controls, pre-symptomatic carriers, phenoconverters, and those with clinically manifest ALS, the analyses proceeded through four steps: Step1 - Using combined data from phenoconverters and those with clinically manifest ALS, we characterized the longitudinal trajectory of protein biomarkers and summarized the biology represented by those biomarkers whose concentrations changed prior to phenoconversion. Using all available data, we visualized the average GAMM plots for proteins grouped by biological theme, demonstrating the shift from compensation (low level adaptive responses that resolve in the years prior to phenoconversion) to collapse (the larger amplitude rise in neurofilament and then microglial proteins in CSF, and skeletal muscle proteins in plasma). Step 2 - Using data from pre-symptomatic carriers and phenoconverters, we performed time-to-event analyses, phenoconversion event prediction and phenoconversion timing estimation to identify candidate susceptibility/risk biomarkers that predict phenoconversion. Step 3 - Using data from phenoconverters and those with clinically manifest ALS, we evaluated whether advanced biological age is a feature of pre-symptomatic or manifest disease. Step 4- We examined the correlation between key CSF proteins quantified through orthogonal immunoassays and measured on the SomaScan platform, and whether the temporal trajectory of synaptic, neuroaxonal and microglial activation biomarkers is preserved across assay techniques.

**Extended Data Figure 2.**
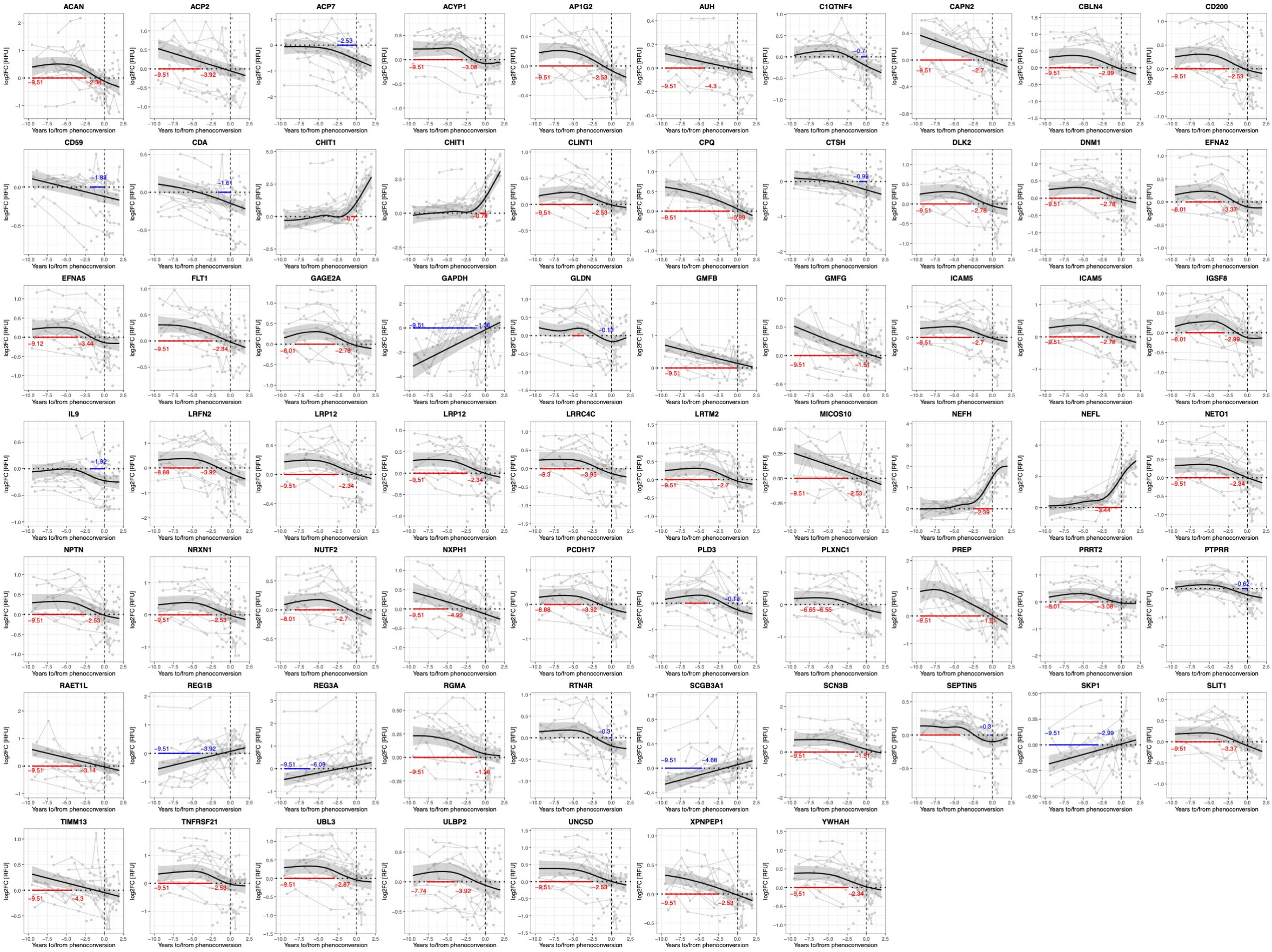
CSF protein biomarker longitudinal trajectories. Trajectories of 46 CSF protein biomarkers (48 somamers, including two for CHIT1) that change pre-symptomatically, based on data from phenoconverters (pre- and post-conversion) and clinically manifest ALS. For the clinically manifest ALS group, estimated date of symptom onset was used as a proxy for timing of phenoconversion. Trajectories were derived from generalized additive mixed model (GAMM) analyses. The y-axis denotes the log2FC (log2FC) in protein abundance relative to age- and sex-matched healthy controls. The dots and connecting lines show the longitudinal data from individual participants. The black curve depicts the estimated mean longitudinal trajectory of protein abundance; the shaded band denotes the 95% Bayesian credible interval around the fitted mean trend. Horizontal red and blue lines indicate the time periods during which protein levels of phenoconverters were, respectively, significantly higher (log2FC > 0) or lower (log2FC < 0) compared to matched controls. The numeric labels mark the approximate timing of significant deviation.

**Extended Data Figure 3.**
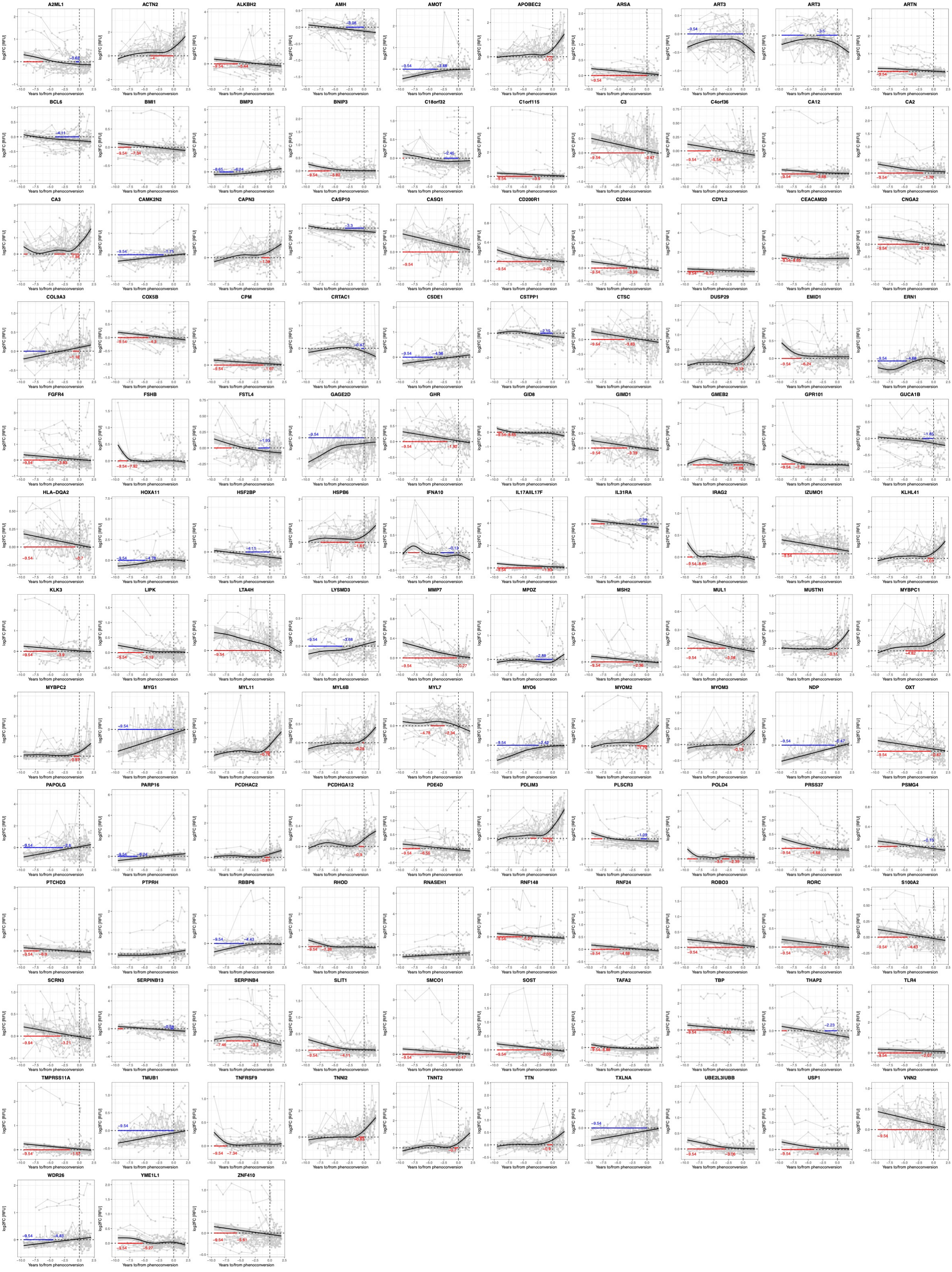
Plasma protein biomarker longitudinal trajectories. Trajectories of 104 CSF protein biomarkers (102 somamers, including two for ART3) that change pre-symptomatically, based on data from phenoconverters (pre- and post-conversion) and clinically manifest ALS. For the clinically manifest ALS group, estimated date of symptom onset was used as a proxy for date of phenoconversion. Trajectories were derived from generalized additive mixed model (GAMM) analyses. The y-axis denotes the log2FC (log2FC) in protein abundance relative to age- and sex-matched healthy controls. The dots and connecting lines show the longitudinal data from individual participants. The black curve depicts the estimated mean longitudinal trajectory of protein abundance; the shaded band denotes the 95% Bayesian credible interval around the fitted mean trend. Horizontal red and blue lines indicate the time periods during which protein levels of phenoconverters were, respectively, significantly higher (log2FC > 0) or lower (log2FC < 0) compared to matched controls. The numeric labels mark the approximate timing of significant deviation.

**Extended Data Figure 4.**
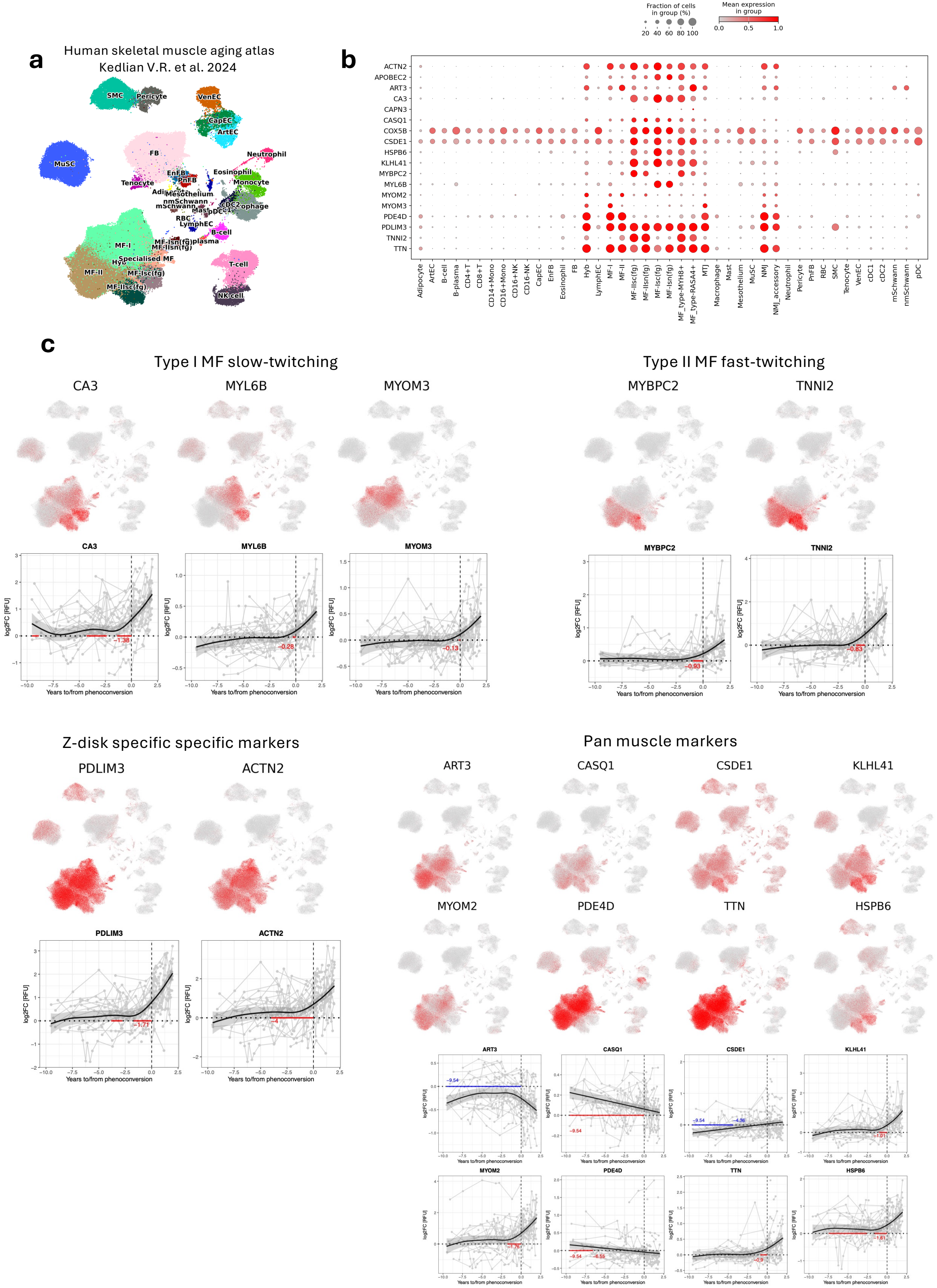
Single cell expression of muscle related genes in human skeletal muscle aging atlas. **(A)** Uniform manifold approximation and projection (UMAP) of single cell human skeletal muscle aging atlas^15^. MF-I, Type I myofiber; MF-II, type II myofiber; MF-Isn (fg), Type I myofiber fragment. **(B)** Dot plot representing the muscle cell type specific mRNA expression from each plasma protein identified in the muscle biological theme in Fig. 2A. **(C)** Markers were grouped by MF-I slow-twitching, MF-II fast-twitching, Z-disk specific markers, and pan-muscle markers. For each group of markers, plots are arranged as vertically paired panels for each marker, with different markers displayed side by side. The top row shows the gene expression overlay on the UMAP described in (A); the corresponding bottom row shows the longitudinal plasma trajectory to illustrate the relative protein abundance (log2fold change) compared to controls during the periods before and after phenoconversion. In addition to phenoconverters, participants with clinically manifest ALS are included with their estimated date of symptom onset used as a proxy for timing of phenoconversion. The dots and connecting lines show the longitudinal data from individual participants. The black curve depicts the estimated mean longitudinal trajectory of protein abundance compared to age- and sex-matched controls in the first layer of generalized additive mixed model (GAMM); the shaded band denotes the 95% Bayesian credible interval (CrI) around the fitted mean trend. Horizonal red lines indicate the time periods during which relative protein abundance is significantly elevated (log2FC>0).

**Extended Data Figure 5.**
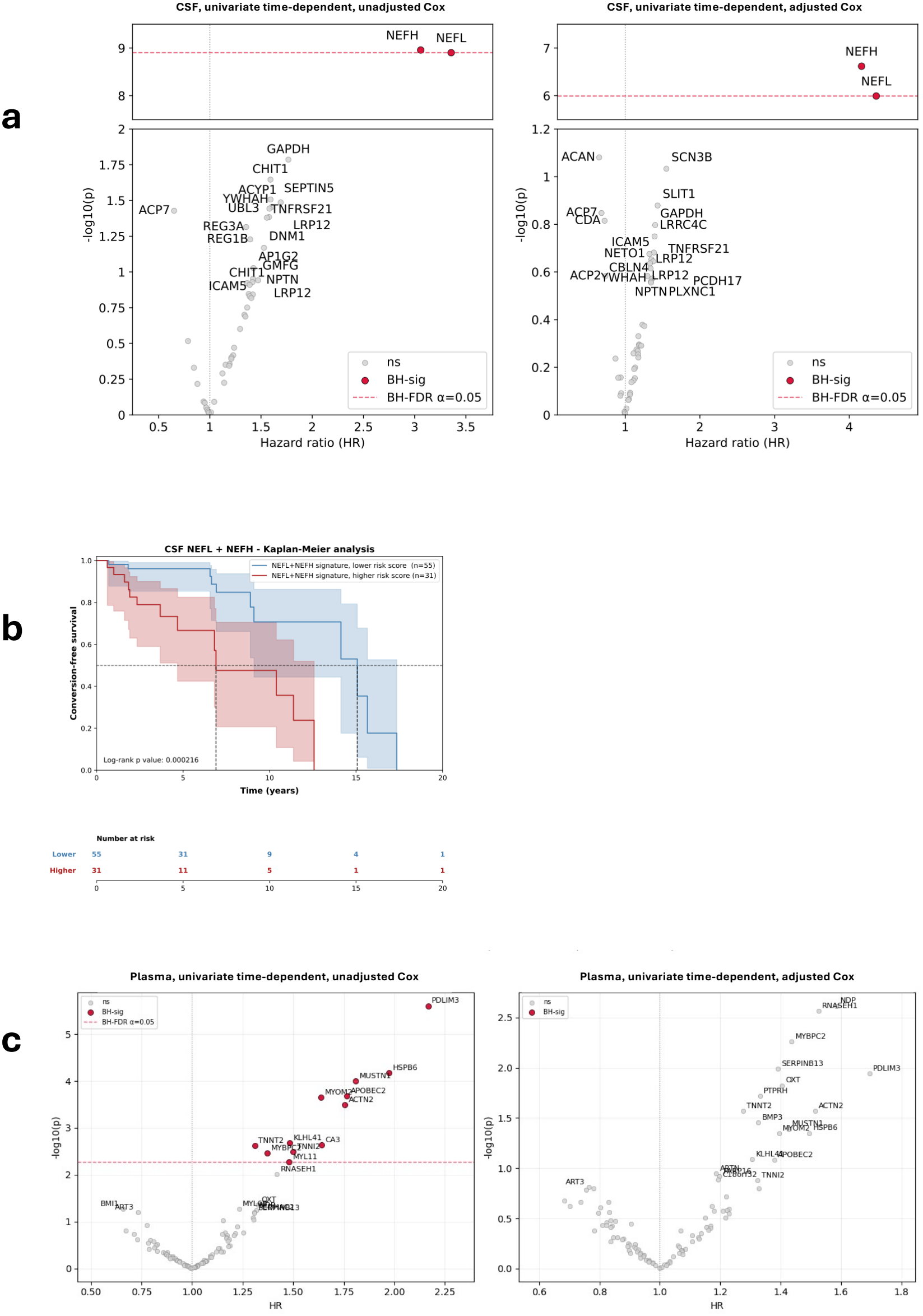
Time-to-phenoconversion. **(A)** Volcano plots showing the association between relative CSF protein abundance, normalized to age- and sex-matched controls, and the hazard of phenoconversion estimated from time-dependent Cox proportional hazards models, either unadjusted or adjusted for age, sex, and genotype as covariates. Each point represents a protein. The x-axis shows hazard ratios per one-standard-deviation increase in plate-corrected relative protein abundance from a univariate (i.e. single protein predictor) model. The y-axis shows two-sided Wald’s z-test P values, on the −log10 scale, for the protein coefficient from a Cox model. The red dashed horizontal line marks the Benjamini-Hochberg (BH) FDR α = 0.05 threshold applied within the 48-somamer generalized additive mixed model (GAMM) shortlist. Significant proteins (BH-FDR <0.05) are shown as solid red circles. **(B)** Kaplan–Meier curves showing phenoconversion-free survival stratified by baseline NEFL+NEFH risk score (mean split) from the baseline Cox model. Individuals in the high-risk group exhibited shorter conversion-free survival compared to those in the low-risk group (median 6.9 years versus 15.1 years; log-rank P =2.16e-04). Shaded areas represent 95% confidence intervals (CIs). **(C)** Volcano plots showing the association between relative plasma protein abundance, normalized to age- and sex-matched controls in the first-layer GAMM and the hazard of phenoconversion estimated from time-dependent Cox proportional hazards models, either unadjusted or adjusted for age, sex, and genotype. Each point represents a protein. The x-axis shows hazard ratios per one-standard-deviation increase in plate-corrected relative protein abundance from a univariate time-dependent Cox model. The y-axis shows two-sided Wald’s z-test P values, on the −log10 scale, for the protein coefficient from a Cox proportional hazards model. The red dashed horizontal line marks the BH-FDR α = 0.05 threshold applied within the 123-somamer GAMM shortlist. Significant proteins (BH-FDR <0.05) are shown as solid red circles.

**Extended Data Figure 6.**
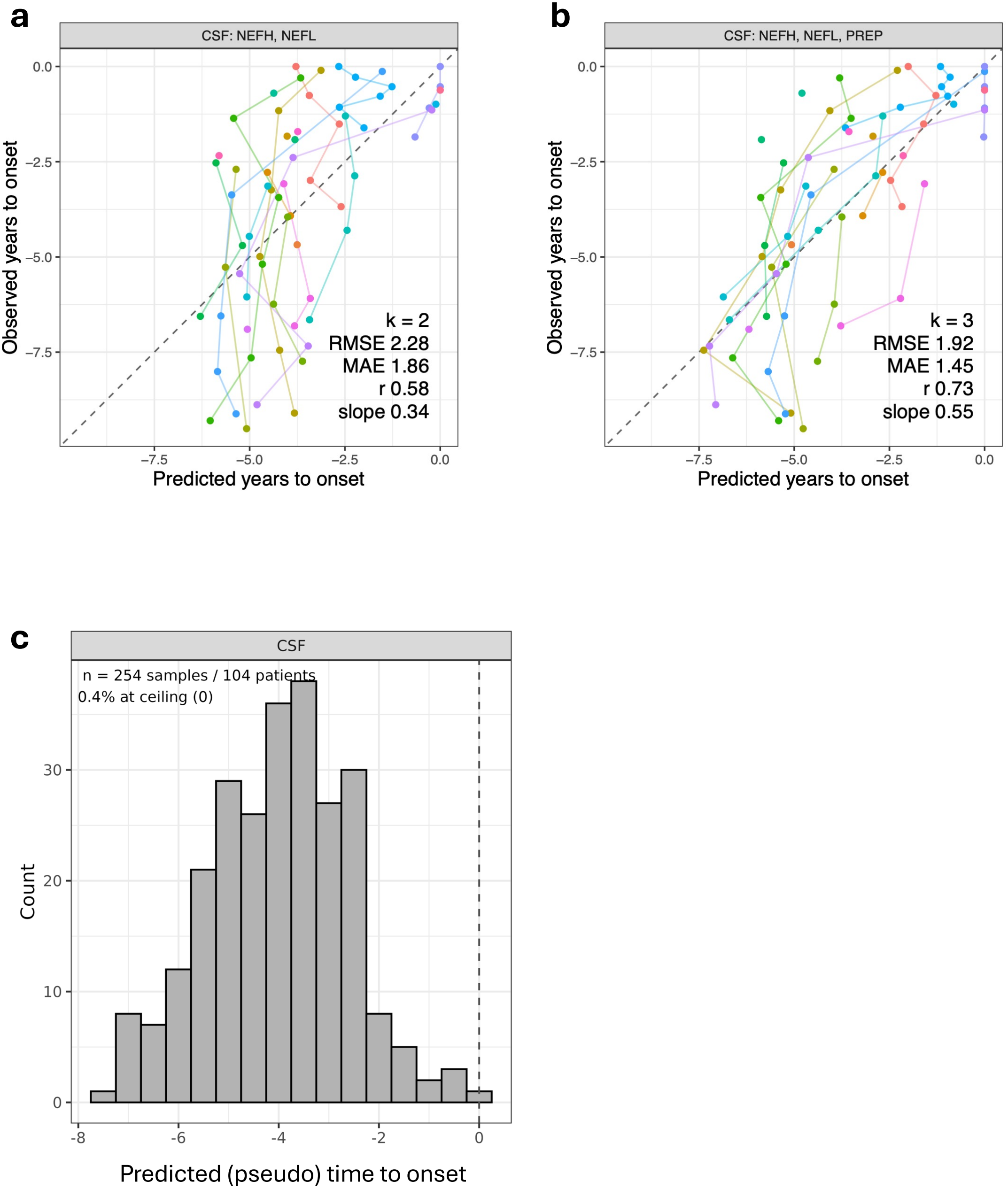
Phenoconversion timing prediction among non-phenoconverters. **(A, B)** Scatterplots illustrating the relationship between observed and estimated (or predicted) time to phenoconversion for a 2-protein panel in CSF (NEFL, NEFH [A]) and 3 protein panel in CSF (NEFL, NEFH and PREP [B]). Each color illustrates data from the same person with biomarker measurements at different time points and solid lines connecting these observations. r, Pearson’s correlation coefficient; MAE, mean absolute error (average absolute difference between predicted and observed); RMSE, root mean square error (average error between predicted and observed). Predicted values are capped at 0. **(C)** Histograms show the distribution of predicted time to phenoconversion (years) for presymptomatic carriers who have not developed clinically manifest ALS at last follow-up, generated by applying the converter-trained Tobit panel (CSF: NEFL, NEFH and PREP) to each individual’s control-adjusted protein residuals. CSF (n = 254 observations from 104 participants; median -4.0 years, interquartile range -5.0 to -3.0). Dashed line, right-censoring boundary corresponding to predicted phenoconversion (0 years); 0.4% (CSF) of predictions fell at this boundary. Predictions are shown per observation (participants contributed multiple longitudinal samples) and are not independent within participant. Because none of these individuals had converted, predictions concentrated away from 0 are consistent with, but do not on their own establish, predictive utility of the CSF panel.

**Extended Data Figure 7.**
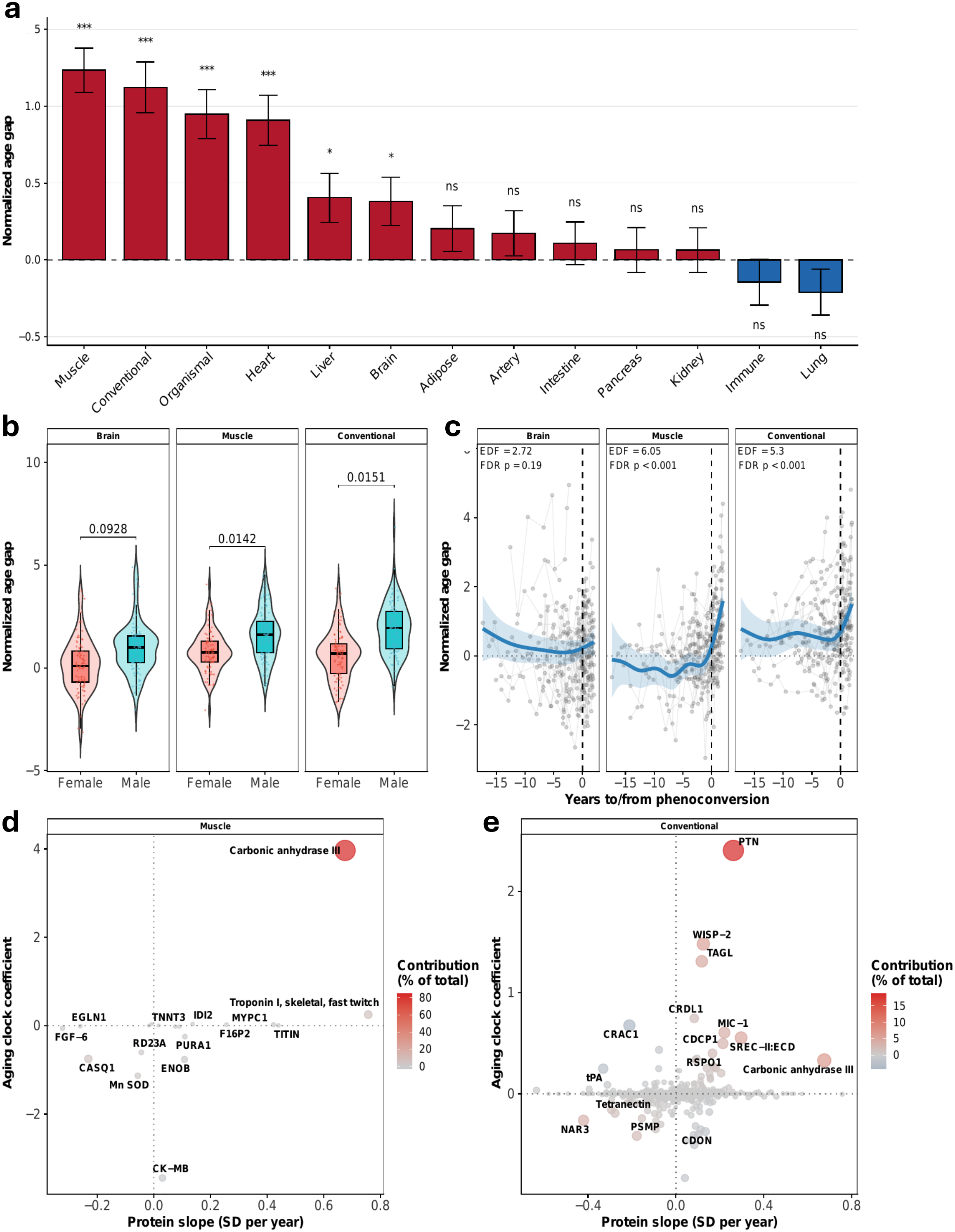
Aging clocks. **(A)** Z-score normalized age gap between clinically manifest ALS (195 samples from 70 individuals) and controls (510 samples from 163 individuals) for each of the 13 aging clocks, from linear mixed-effects models adjusted for chronological age and sex. Positive values (red bars) indicate accelerated and negative values (blue bars) decelerated biological aging in clinically manifest individuals relative to controls. Error bars represent standard errors of the model estimates. FDR-corrected p-values: * p < 0.05, ** p < 0.01, *** p < 0.001, ns = not significant. **(B)** Z-score normalized age gap in male (blue; 91 samples from 31 individuals) and female (red; 90 samples from 36 individuals) clinically manifest ALS for the brain, muscle and conventional clocks, with males restricted to the disease-duration range of females. Box plots show median (center line), interquartile range (box) and whiskers extending to 1.5x interquartile range; points show individual samples. FDR-corrected p-values are from linear mixed-effects models adjusted for chronological age and years since onset of weakness. **(C)** Z-score normalized age gap as a function of years to/from phenoconversion up until 2 years since phenoconversion, for the brain, muscle and conventional clocks (303 samples from 78 individuals). Blue lines and shaded bands show group-level trajectories from generalized additive mixed models (GAMMs) with 95% Bayesian credible interval (CrI) around the fitted mean trend; grey points and lines show individual observations and participant trajectories. Each panel is annotated with the effective degrees of freedom (EDF) and the FDR-corrected p-value of the smooth term. (**D, E)** Protein contributions to the increase in age gap between 1 year before and 2 years after phenoconversion (155 samples from 66 individuals) for the muscle (D) and conventional (E) clocks. Each point is a clock protein: x axis indicates change in protein level over time (standard deviations per year); y axis indicates clock coefficient; point size and color indicate contribution (coefficient x protein slope) as a percentage of the summed positive contributions, with red increasing and blue decreasing the age gap. The 15 proteins with the largest absolute contributions are labelled.

**Extended Data Figure 8.**
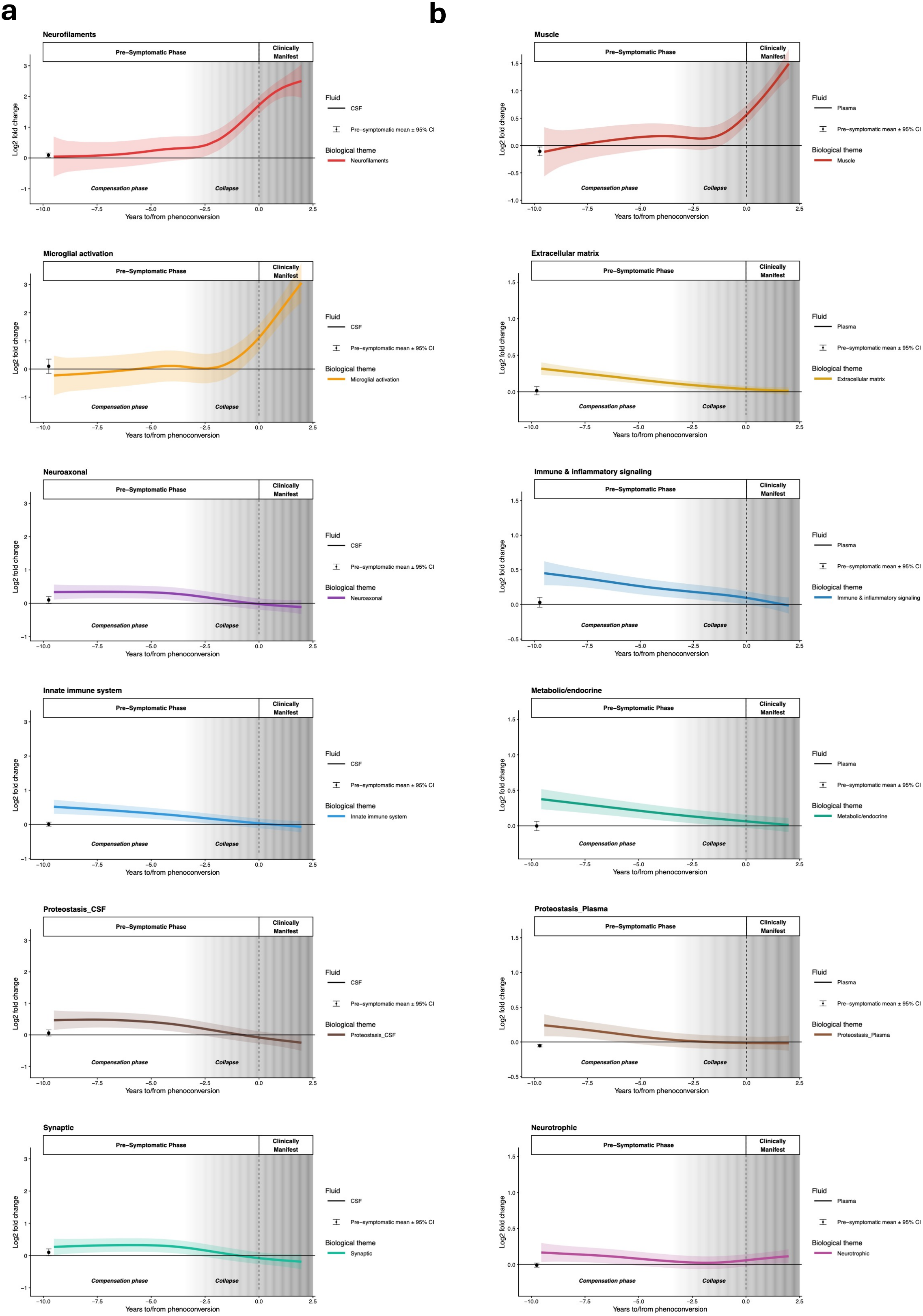
Summary GAMM plots for each biological theme. Summary GAMM plots for each biological theme, in **(A)** CSF and **(B)** plasma. In CSF, synaptic includes all 12 synaptic markers shown in Fig. 1A , neuroaxonal includes SCN3B, TNFRSF21, YWHAH, CAPN2, EFNA5, SLIT1; proteostatic includes PREP, ACP2, PLD3, UBL3; innate immune system includes GMFB, CD200, GMFG, RAET1L; neurofilaments include NEFL, NEFH; and microglial activation includes CHIT1. In plasma, the following representative proteins were selected to represent individual biological theme: PDLIM3, MYOM2, ACTN2, KLHL41, TNNT2, TNNi2, MYL11, CA3 (muscle); MMP7 (extracellular matrix); ILA17A | IL17F , LT4H, CD200R1 (immune & inflammatory signaling); OXT, CA2, GHR (metabolic & endocrine); YME1L1, UBE2K3 | UBB, GID8, USP1, MUL1, BNIP3, RNF148, HSPB6, SERPINB13, A2ML1 (proteostasis); and PCDHGA12, SLIT1, ROBO3, ARTN, PCDHAC2, TAFA2 (neurotrophic). The x-axis shows years to/from phenoconversion whereas the y-axis shows Log2FC relative to age- and sex-matched controls. Colored line indicates average Log2FC for each set of proteins, grouped by biological theme, with lighter shaded region showing the 95% confidence intervals. The box and whisker plot to the left of the curve summarizes the average log2FC and 95% CI for relative protein abundance among pre-symptomatic carriers who have not yet phenoconverted. Vertical dashed line at time 0 indicates timing of phenoconversion to clinically manifest disease. Gradient of white-to-grey background shading indicates the transition from compensation to collapse in the ∼2-3 years prior to phenoconversion.

## REFERENCES

1. Benatar M, Wuu J. Presymptomatic studies in ALS: rationale, challenges, and approach. Neurology 2012;79:1732–1739.

2. Benatar M, Wuu J, Andersen PM, Lombardi V, Malaspina A. Neurofilament light: A candidate biomarker of pre-symptomatic ALS and phenoconversion. Annals of neurology 2018;84:130–139.

3. Benatar M, Wuu J, Lombardi V, et al. Neurofilaments in pre-symptomatic ALS and the impact of genotype. Amyotroph Lateral Scler Frontotemporal Degener 2019;20:538–548.

4. Fuchs E, Cleveland DW. A structural scaffolding of intermediate filaments in health and disease. Science 1998;279:514–519.

5. Khalil M, Teunissen CE, Otto M, et al. Neurofilaments as biomarkers in neurological disorders. Nature reviews Neurology 2018;14:577–589.

6. Ran X, Wuu J, Qin ZS, et al. Longitudinal plasma proteomics predict phenoconversion to clinically manifest ALS. Nature medicine 2026.

7. Benatar M, Turner MR, Wuu J. Defining pre-symptomatic amyotrophic lateral sclerosis. Amyotroph Lateral Scler Frontotemporal Degener 2019;20:303–309.

8. Turner MR. Inverting the logic in amyotrophic lateral sclerosis. Brain : a journal of neurology 2025;148:3783–3786.

9. Marshall KL, Farah MH. Axonal regeneration and sprouting as a potential therapeutic target for nervous system disorders. Neural Regen Res 2021;16:1901–1910.

10. Martineau E, Di Polo A, Vande Velde C, Robitaille R. Dynamic neuromuscular remodeling precedes motor-unit loss in a mouse model of ALS. Elife 2018;7.

11. Eisen A, Swash M. Clinical neurophysiology of ALS. Clinical neurophysiology : official journal of the International Federation of Clinical Neurophysiology 2001;112:2190–2201.

12. Kleinerova J, Querin G, Pradat PF, Siah WF, Bede P. New developments in imaging in ALS. Journal of neurology 2025;272:392.

13. Benatar M, Stanislaw C, Reyes E, et al. Presymptomatic ALS genetic counseling and testing: Experience and recommendations. Neurology 2016;86:2295–2302.

14. Benatar M, Cai X, McDermott MP, et al. Proposed Research Criteria for Mild Motor Impairment as a Prodromal Syndrome in Amyotrophic Lateral Sclerosis. Neurology 2025;105:e213917.

15. Kedlian VR, Wang Y, Liu T, et al. Human skeletal muscle aging atlas. Nat Aging 2024;4:727–744.

16. Lundberg S. A unified approach to interpreting model predictions. arXiv preprint arXiv:170507874 2017.

17. Dergai O, Wuu J, Koziczak-Holbro M, et al. Skeletal Muscle Biomarkers of Amyotrophic Lateral Sclerosis: A Large-Scale, Multi-Cohort Proteomic Study. Annals of neurology 2026;99:393–407.

18. Zou H, Hastie T. Regularization and variable selection via the elastic net. Series B Statistical Methodology 2005;67:301–320.

19. Oh HS, Le Guen Y, Rappoport N, et al. Plasma proteomics links brain and immune system aging with healthspan and longevity. Nature medicine 2025;31:2703–2711.

20. Oh HS, Rutledge J, Nachun D, et al. Organ aging signatures in the plasma proteome track health and disease. Nature 2023;624:164–172.

21. Grassano M, Moglia C, Palumbo F, et al. Sex Differences in Amyotrophic Lateral Sclerosis Survival and Progression: A Multidimensional Analysis. Annals of neurology 2024;96:159–169.

22. Gray E, Thompson AG, Wuu J, et al. CSF chitinases before and after symptom onset in amyotrophic lateral sclerosis. Annals of clinical and translational neurology 2020;7:1296–1306.

23. Svarcbahs R, Jantti M, Kilpelainen T, et al. Prolyl oligopeptidase inhibition activates autophagy via protein phosphatase 2A. Pharmacol Res 2020;151:104558.

24. Svarcbahs R, Julku U, Kilpelainen T, Kyyro M, Jantti M, Myohanen TT. New tricks of prolyl oligopeptidase inhibitors - A common drug therapy for several neurodegenerative diseases. Biochem Pharmacol 2019;161:113–120.

25. Conant K, Wang Y, Szklarczyk A, Dudak A, Mattson MP, Lim ST. Matrix metalloproteinase-dependent shedding of intercellular adhesion molecule-5 occurs with long-term potentiation. Neuroscience 2010;166:508–521.

26. Gahmberg CG, Ning L, Paetau S. ICAM-5: A Neuronal Dendritic Adhesion Molecule Involved in Immune and Neuronal Functions. In: Berezin V, Walmod PS, eds. Cell Adhesion Molecules: Implications in Neurological Diseases. New York, NY: Springer New York, 2014: 117–132.

27. Bodine SC, Baehr LM. Skeletal muscle atrophy and the E3 ubiquitin ligases MuRF1 and MAFbx/atrogin-1. Am J Physiol Endocrinol Metab 2014;307:E469–484.

28. Luther PK. The vertebrate muscle Z-disc: sarcomere anchor for structure and signalling. J Muscle Res Cell Motil 2009;30:171–185.

29. Ulbricht A, Hohfeld J. Tension-induced autophagy: may the chaperone be with you. Autophagy 2013;9:920–922.

30. Hoek RM, Ruuls SR, Murphy CA, et al. Down-regulation of the macrophage lineage through interaction with OX2 (CD200). Science 2000;290:1768–1771.

31. Walker DG, Dalsing-Hernandez JE, Campbell NA, Lue LF. Decreased expression of CD200 and CD200 receptor in Alzheimer’s disease: a potential mechanism leading to chronic inflammation. Experimental neurology 2009;215:5–19.

32. Decourt B, Sabbagh MN, Mielke MM. Large-scale proteomics project seeks cures for neurodegenerative diseases. Nature medicine 2025;31:2488–2489.

33. Lee I, Garret MA, Wuu J, et al. Body mass index is lower in asymptomatic C9orf72 expansion carriers but not in SOD1 pathogenic variant carriers compared to gene negatives. Amyotroph Lateral Scler Frontotemporal Degener 2024;25:672–679.

34. Tzeplaeff L, Galhoz A, Meijs C, et al. Identification of a presymptomatic and early disease signature for amyotrophic lateral sclerosis (ALS): protocol of the premodiALS study. Neurol Res Pract 2025;7:56.

35. Candia J, Daya GN, Tanaka T, Ferrucci L, Walker KA. Assessment of variability in the plasma 7k SomaScan proteomics assay. Sci Rep 2022;12:17147.

36. Emilsson V, Ilkov M, Lamb JR, et al. Co-regulatory networks of human serum proteins link genetics to disease. Science 2018;361:769–773.

37. Kaiser S, Zhang L, Mollenhauer B, et al. A proteogenomic view of Parkinson’s disease causality and heterogeneity. NPJ Parkinsons Dis 2023;9:24.

38. Kauffmann A, Gentleman R, Huber W. arrayQualityMetrics--a bioconductor package for quality assessment of microarray data. Bioinformatics 2009;25:415–416.

39. Kolde R, Laur S, Adler P, Vilo J. Robust rank aggregation for gene list integration and meta-analysis. Bioinformatics 2012;28:573–580.

40. Bates D, Mächler M, Bolker B, Walker S. Fitting Linear Mixed-Effects Models Using lme4. Journal of Statistical Software 2015;67:1–48.

41. Wood SN. Stable and Efficient Multiple Smoothing Parameter Estimation for Generalized Additive Models. Journal of the American Statistical Association 2004;99:673–686.

